# Waveform-Based Calibration of Inspiratory Triggering in a Ventilator–Lung Model of Pressure-Support Ventilation

**DOI:** 10.64898/2026.12.19.26371030

**Authors:** Suvakash Dey, Suvin Shetty, Arpita Dwivedy, Bradford J. Smith, Deepak K. Agrawal

## Abstract

**Background and objective:** Models of pressure-support ventilation (PSV) can generate waveforms using prescribed patient effort, but reconstructing recorded interactions also requires reproducing the ventilator response. We investigated how trigger parameters could be calibrated from recorded airway pressure and flow while accounting for the number and timing of assisted inspirations.

**Methods:** A pneumatic model of controlled ventilation was adapted to incorporate respiratory mechanics, waveform-derived residual pressure, pressure-triggered inspiration and flow-cycled expiration. Using recordings from one patient, respiratory mechanics were estimated from 119 passive breaths, and trigger threshold and persistence duration were calibrated using 43 PSV waveforms. Parameter combinations were ranked by waveform agreement after requiring agreement in inspiration counts. The selected parameters were applied to 126 separate evaluation waveforms.

**Results:** Of 45 parameter combinations, 18 satisfied the completion and inspiration-count criteria. The selected controller reproduced the assigned inspiration counts in all evaluation waveforms, with median pressure and flow *R*^2^ values of 0.976 and 0.983, respectively. The median absolute onset difference relative to the recorded pressure notch was 18 ms. However, one waveform with a matching inspiration count exhibited a delay of 453 ms.

**Conclusions:** Combining waveform-derived residual pressure with explicit phase switching enables examination of the influence of trigger settings on patient-ventilator interactions. Although inspiration-count agreement and waveform similarity alone were insufficient to establish timing agreement, the model enabled investigation of the reasons for differences in the ventilator response. The approach provides a basis for studying patient-ventilator dyssynchrony and examining the effects of controller settings using recorded clinical waveforms.

## 1 Introduction

During pressure-support ventilation (PSV), patient effort initiates inspiratory support, while the ventilator determines the timing and magnitude of the delivered support. A mismatch between patient effort and the ventilator response may result in patient–ventilator dyssynchrony, including ineffective efforts and repeated triggering [1, 2]. Such events are of interest because altered timing and delivery can affect the mechanical load on the lung. For example, Sottile et al. reported associations between several forms of dyssynchrony and increased tidal volume and dynamic transpulmonary pressure [3]. Moreover, a systematic review found associations between patient–ventilator dyssynchrony and prolonged ventilation and intensive-care stays [4]. These findings motivate the study of how patient effort and ventilator control together shape the observed breath.

Airway pressure and flow are routinely recorded during ventilation and provide a useful starting point for studying this interaction [5, 6]. Their interpretation, however, is not straightforward because the same signals reflect respiratory mechanics, patient effort, and ventilator behavior. The single-compartment equation of motion describes the pressure required to overcome the resistive and elastic load [7, 8]. During assisted breathing, an additional contribution arises from patient effort, so it is difficult to estimate respiratory mechanics and patient effort simultaneously from airway signals alone. Constrained and sparse optimization have been used to address this problem [9–12]. Alternatively, when a passive interval is available, mechanics can be estimated assuming no patient effort and then used to interpret assisted breaths [13]. However, the resulting estimate of patient effort remains dependent on the mechanical assumptions [14]. Hence, recent work has used oesophageal pressure to assess the physiological accuracy of waveform-derived estimates during PSV [15].

Besides estimating respiratory mechanics and patient effort, computational models can help explain the waveform features that arise during ventilation. Smith et al. used a computational lung model to relate different mechanical breath profiles to tissue distension and recruitment in an experimental model of lung injury [16]. Agrawal et al. subsequently developed a waveform model in which parameters represent features of pressure and volume associated with lung mechanics, ventilator settings, and patient–ventilator interaction [17]. Their later work introduced deformations to quantify flow-limited dyssynchrony from waveform features [18]. Related hypothesis-driven models have also been used to characterize clinical ventilator waveforms [19].

A complementary approach is to model the ventilator and its interaction with the patient explicitly, so that changes in waveform shape can be related to the response of the controller. Virtual patient models have been constructed from clinical waveforms, including models that reconstruct breaths with dyssynchrony [20, 21]. Tamburrano et al. developed a pneumatic model for controlled ventilation and identified patient-triggered inspiration as an extension of their work [22, 23]. For assisted ventilation, Hao et al. and van Diepen et al. used ventilator models with prescribed patient effort to study synchrony and generate PSV waveforms [24, 25]. Such waveform generation has supported both dyssynchrony detection and generative modeling [26–28]. More recently, Lindup et al. used clinical recordings to identify reduced-order models of PSV interaction [29]. Here, we adapt the pneumatic model of Tamburrano et al. to generate PSV waveforms using residual pressure derived from the recording. This allows us to examine the effects of trigger settings for the same residual pressure without changing ventilator settings during patient care.

Since the trigger settings determine when the ventilator initiates inspiratory support, their selection is important for reproducing the recorded interaction. However, waveform agreement alone does not ensure agreement in the number or timing of assisted inspirations. We investigated these distinctions using pressure and flow from a clinical recording containing passive pressure-controlled ventilation (PCV) and PSV. The study comprised three stages. First, we estimated respiratory mechanics during PCV to establish a common mechanical baseline (Fig. 1a). Second, we used this baseline to calculate residual pressure for each PSV waveform (Fig. 1b). Third, we calibrated the modified ventilator–lung model by requiring agreement in inspiration counts before ranking the waveform scores (Fig. 1c). The PSV waveforms were divided chronologically into development and evaluation groups. We selected the trigger settings using the development group and applied them to the evaluation group without further adjustment. Our aim was to examine whether the same controller could reproduce different recorded responses, rather than determine the actual ventilator settings or independently measure patient effort.

**Figure 1:**
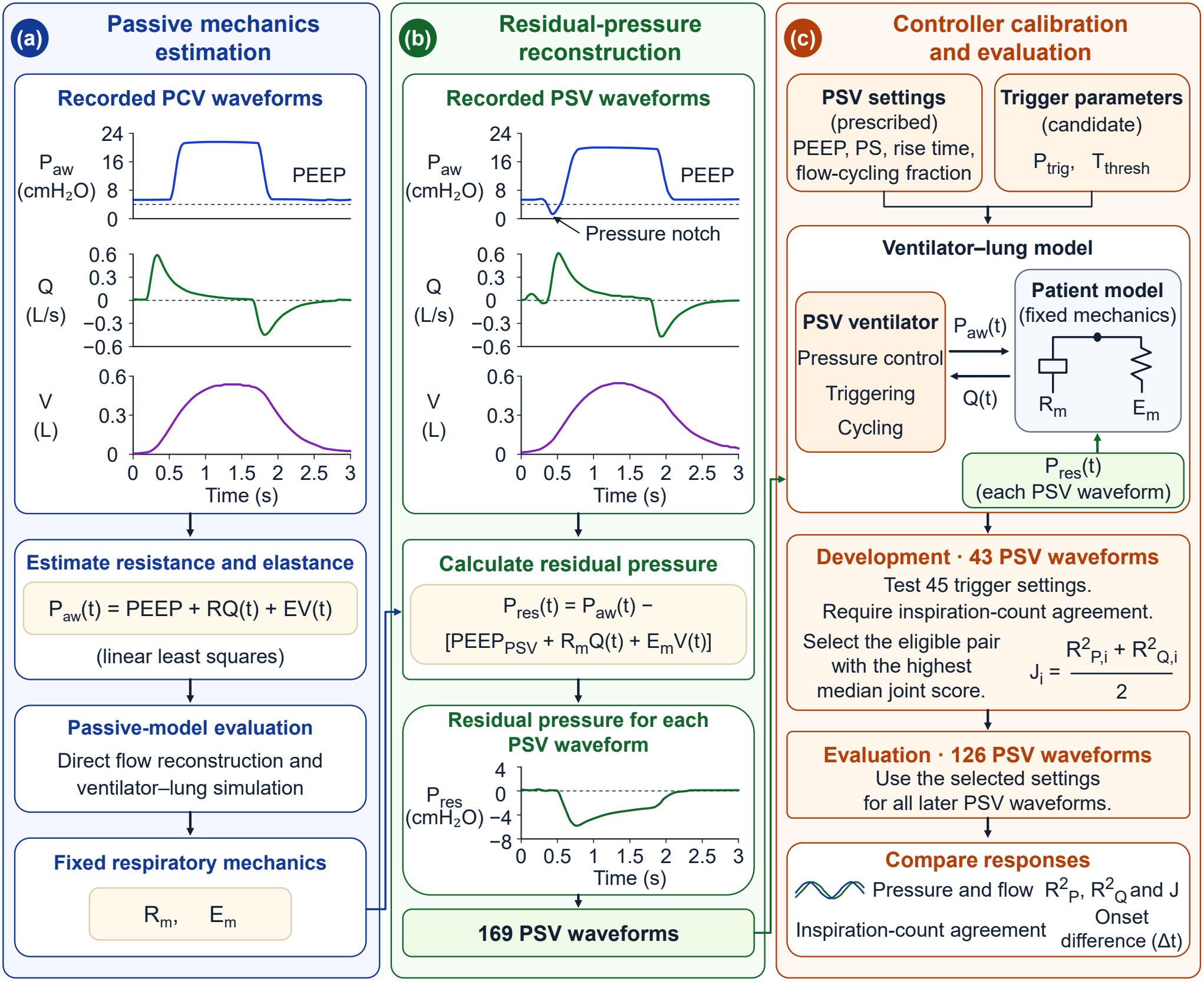
Study workflow. (a) Passive mechanics estimation. (b) Residual-pressure reconstruction. (c) Controller calibration and evaluation. Waveform sketches are illustrative.

## 2 Materials and methods

### 2.1 Data collection and waveform preparation

We retrospectively analyzed ventilator waveforms from an adult patient at risk of acute respiratory distress syndrome (ARDS), admitted to the intensive care unit at Dr. L. H. Hiranandani Hospital, Mumbai. Informed consent was obtained in accordance with the approved study protocol. Data were collected using a Maquet Servo-i ventilator connected to a laptop running Vital Recorder, following the data-collection protocol [30] approved by the Institutional Ethics Committee of Dr. L. H. Hiranandani Hospital (registration no. ECR/797/Inst/MH/2016) and the Institutional Ethics Committee of the Indian Institute of Technology Bombay (IITB-IEC/2024/022). Pressure and flow were sampled at 62.5 Hz. Four recordings, with a combined duration of 41 h 38 min, were available for this patient. We selected the first recording (approximately 13 h 10 min) because it contained a period suitable for estimating passive respiratory mechanics and a subsequent period of PSV. Since the ventilator settings were not recorded continuously, the total number of breaths in each ventilation mode could not be determined from the settings log.

To establish the mechanical baseline, we visually selected a 6-min window beginning approximately 125 min into the recording, within a longer period of regular respiratory timing. The respiratory rate was 20 breaths/min, the inspiratory duration was approximately 1 s, and the recorded expired tidal volumes ranged from 444 to 453 mL. The pressure waveforms showed a reproducible rise and plateau, whereas inspiratory flow decelerated towards zero before expiration. These characteristics motivated the assumption of passive PCV, although the absence of patient effort was not confirmed independently. For PSV, we selected the window around the first recorded pressure-support setting (approximately 778 min), with pressure support of 15 cmH_2_O above a positive end-expiratory pressure (PEEP) of 4 cmH_2_O. After segmentation, the two windows yielded 119 consecutive passive breaths and 169 consecutive PSV waveforms. The recording windows and units are given in Supplementary Note S1 and Table S1.

To apply the mechanical model and compare individual waveform responses, we first divided each recording window using waveform-based breath segmentation [30]. Each PSV waveform consists of paired pressure and flow signals. A waveform may contain zero, one, or two assisted inspirations and therefore does not necessarily correspond to a single assisted breath (Supplementary Fig. S1). To retain short inspiratory excursions during PSV, we used a shorter positive-flow requirement. We also retained the pressure dip preceding inspiration by refining the waveform start to the most recent crossing of PEEP before inspiratory flow onset. When no crossing was found, the sample closest to PEEP was used. Volume change was calculated by trapezoidal integration of flow from the waveform start. The PSV waveforms were divided chronologically into development (43 waveforms) and evaluation (126 waveforms) groups. Segmentation and split details are provided in Supplementary Note S1.

### 2.2 Estimation of passive respiratory mechanics

To reproduce passive ventilation using the ventilator–lung model, we first estimated the ventilator settings, including PEEP, inspiratory pressure increment, respiratory rate, inspiratory and expiratory durations, and pressure rise time, from the recorded PCV waveforms (Supplementary Note S1 and Fig. S2). We then estimated respiratory mechanics from the passive breaths using the single-compartment equation of motion. Given the short duration of the selected PCV recording, we expected limited variation in respiratory mechanics. To examine this variation, resistance *R*_*i*_ and elastance *E*_*i*_ were estimated separately for each passive breath *i* by least squares using the single-compartment equation of motion [7],

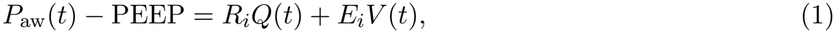

where *P*_aw_ is airway pressure, *Q* is flow and *V* is the volume change relative to the start of the breath. PEEP was held fixed at the value estimated from the PCV recording. Unlike the ventilator–lung model described in Section 2.3, this equation relates airway pressure, flow, and volume change without explicitly modeling the ventilator.

To examine whether a common set of resistance and elastance values could adequately represent the passive breaths, we reconstructed flow from the measured airway pressure using two approaches. In the first, we used the resistance and elastance estimated separately for each breath, whereas in the second, we used their median values for all breaths. In both approaches, volume change was initialized to zero and updated using forward Euler integration. We then compared the reconstructed and recorded flow to assess whether using median coefficients affected reconstruction accuracy (Fig. 2a and Supplementary Table S2). Based on this comparison, we adopted the median resistance and elastance, *R*_*m*_ and *E*_*m*_, as a common mechanical baseline for calculating residual pressure during PSV. These coefficients were assumed to remain constant during PSV, thereby avoiding the need to estimate respiratory mechanics and patient effort simultaneously. Moreover, keeping the mechanical load fixed allowed us to examine how the pressure-trigger threshold and persistence duration affected the simulated ventilator response.

**Figure 2:**
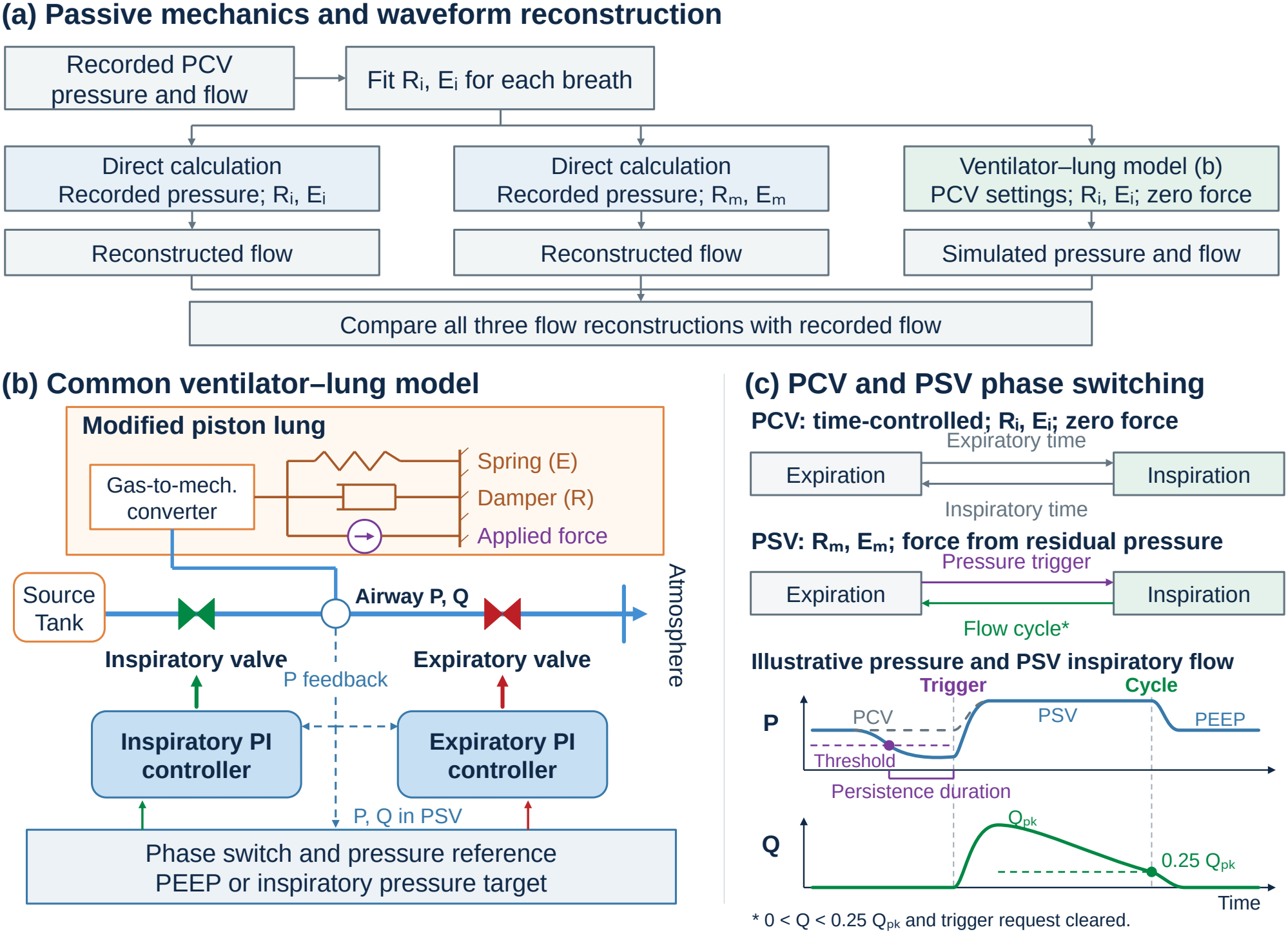
Passive-flow reconstruction and the ventilator–lung model. (a) Three approaches to passive-flow reconstruction. (b) Pneumatic circuit, PI pressure regulation and modified lung model with a spring, damper and applied force. Dashed arrows indicate pressure and flow feedback. (c) Mode-specific mechanical inputs and phase-switching logic. Waveform sketches are illustrative. The dashed grey trace shows PCV without the pressure dip, while vertical guides indicate the onset and end of assisted inspiration during PSV. *Q*_pk_ denotes peak inspiratory flow.

### 2.3 Ventilator–lung model

To study how the ventilator responds to patient effort, we adapted the Simulink/Simscape model developed by Tamburrano et al. for pressure- and volume-controlled ventilation [22, 23]. The pneumatic circuit, valves, sensors, and piston lung were retained, such that pressure and flow were generated by the interaction between the ventilator and the mechanical load rather than prescribed from the recording. The original lung model used separate gas restrictions for inspiration and expiration. We replaced these restrictions with a mechanical damper in parallel with the piston spring, allowing the fitted resistance and elastance to be assigned to the lung model. Moreover, a force was applied to the lung piston to represent patient effort. This force was zero during PCV and was derived from residual pressure during PSV (Fig. 2b and Section 2.4). The model overview, modifications and parameter conversions are detailed in Supplementary Note S2 and Figs. S3 and S4.

The PCV and PSV simulations share the same pneumatic circuit and proportional–integral (PI) regulators. These regulators compare the pressure reference with the simulated airway pressure and adjust the inspiratory and expiratory valve openings. During inspiration, the pressure reference rises from PEEP to the inspiratory target, whereas during expiration it returns to PEEP. The phase-switching logic determines when the pressure reference changes and which regulator is active (Fig. 2b,c). For PCV, we retained the time-controlled phase transitions. However, to allow patient effort to initiate assistance during PSV, we implemented pressure-triggered inspiration and flow-cycled expiration. Inspiration began when simulated airway pressure (relative to atmospheric pressure) remained at or below the trigger threshold for longer than the specified persistence duration. This requirement prevented brief pressure excursions from initiating assistance. After inspiration began, the controller tracked peak inspiratory flow and requested expiration when positive flow fell below 25% of that peak, provided that the pressure-trigger request was no longer active. The same downstream simulated pressure was used for valve regulation, triggering, and comparison with the recorded pressure. Thus, the controller responded to the pressure and flow generated within the model rather than directly to the applied force or the recorded waveforms. In addition to pressure and flow, the model provides the number and timing of simulated inspirations. This controller does not replicate the commercial Servo-i controller [31].

To ensure that comparisons between trigger settings were made from the same initial conditions, each waveform was simulated independently from a common initial model state. The final state of one simulation was therefore not carried forward to the next. Details of the initial-state preparation, model settings, numerical solver and controller logic are provided in Supplementary Note S2 and Tables S3–S5.

### 2.4 Passive waveform reconstruction and representation of patient effort

The direct calculation reconstructs flow from measured pressure, whereas the ventilator–lung model generates both pressure and flow. To assess the effect of generating pressure within the model, we simulated each passive breath using its estimated resistance and elastance, the PCV settings, and zero applied force. We then compared the flow obtained from the ventilator–lung model with that obtained from the direct calculation using the same breath-specific coefficients (Fig. 2a). Both reconstructions were evaluated at the recorded sample times over their common time interval, using linear interpolation where necessary. Using the median mechanical coefficients, we calculated residual pressure for each PSV waveform as:

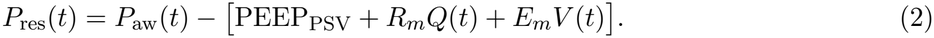

The bracketed term represents the airway pressure required to produce the recorded flow and volume change in the absence of patient effort, under the assumed respiratory mechanics. Subtracting this pressure from the recorded airway pressure gives residual pressure, which is used to represent patient effort in the ventilator–lung model. Negative residual pressure generates an applied force in the inspiratory direction. However, even in the absence of patient effort, residual pressure may be nonzero because of limitations of the mechanical model. Moreover, changes in respiratory mechanics between PCV and PSV may also contribute to residual pressure. To examine the magnitude of residual pressure under passive conditions, we applied the same calculation to the PCV breaths using the corresponding PEEP. We then extracted the minimum residual pressure from each passive breath and PSV waveform to compare the magnitude of negative pressure excursions between the two ventilation modes. Numerical summaries are provided in Supplementary Table S2.

### 2.5 Controller calibration and evaluation

The objective of controller calibration was to identify a common set of trigger parameters that could reproduce the recorded ventilator response during PSV. To achieve this, the calibration and evaluation were performed in four stages.

#### Simulation and comparison of inspiration counts

Since the initiation of inspiration in the model depends on both the pressure-trigger threshold and persistence duration, we evaluated 45 combinations of these two parameters using the development waveforms. For each waveform, residual pressure was kept unchanged across simulations so that differences in the simulated response could be attributed to changes in the trigger parameters. To examine whether the model reproduced the triggering behavior of the ventilator, we compared the number of simulated inspirations with that identified from the recorded waveforms. Each transition from expiration to inspiration in the model was counted as an assisted inspiration. The recorded waveforms included those with zero, one, or two assisted inspirations (Supplementary Note S3 and Fig. S5).

#### Quantification of waveform agreement

To assess how closely the model reproduced the recorded pressure and flow, the simulated signals were interpolated to the recorded sample times, with endpoint extrapolation where necessary. Agreement was quantified separately for pressure and flow using

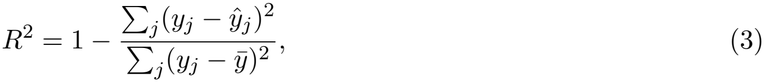

where *y*_*j*_ and *ŷ*_*j*_ denote the recorded and simulated samples, respectively, and 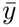 is the mean of the recorded samples. For each waveform *i*, a joint waveform score *J*_*i*_ was calculated as the mean of the pressure and flow *R*^2^ values.

#### Selection of trigger parameters

Since a high waveform score does not necessarily indicate that the correct number of inspirations was reproduced, we considered only those parameter combinations for which all development simulations were completed successfully, matched the assigned inspiration counts and yielded finite waveform scores. Among these combinations, we selected the one with the highest median joint waveform score across the development waveforms. The median was used to reduce the influence of individual waveforms with unusually low scores. Since small variations in the recorded signals can lead to low *R*^2^ values even for small absolute errors, we also examined whether excluding the zero-inspiration waveforms from scoring affected the ranking, while retaining the original eligibility criterion (Supplementary Note S3 and Table S6).

#### Evaluation of the selected trigger parameters

The selected trigger parameters were applied to the evaluation waveforms without further adjustment. Residual pressure was calculated separately for each waveform from its recorded pressure and flow. The evaluation therefore examined whether the selected trigger parameters could reproduce the ventilator response across waveforms not used for calibration, rather than independently predicting the waveforms. In addition to comparing inspiration counts and waveform scores, we examined whether the model reproduced the timing of assisted inspirations. Since an independent measurement of inspiration onset was unavailable, we used the pressure notch preceding the steepest early rise in the smoothed recorded pressure as a waveform-based reference. The onset difference was calculated by subtracting the recorded notch time from the simulated inspiration onset time. This comparison was restricted to waveforms with one assigned and one simulated inspiration and an accepted pressure notch. The onset differences were summarized using the median and interquartile range. The notch-detection procedure is described in Supplementary Note S4 and Fig. S6.

## 3 Results

### 3.1 Passive respiratory mechanics and flow reconstruction

We first examined whether a common set of mechanical coefficients could adequately represent the passive breaths. Resistance and elastance varied little across the passive interval (Fig. 3a,b and Supplementary Table S2). Moreover, direct flow reconstruction from the measured airway pressure yielded nearly identical scores when using breath-specific and median mechanical coefficients. These results supported the use of median resistance and elastance as a common mechanical baseline for calculating residual pressure during PSV. We next examined how well the ventilator–lung model reproduced passive ventilation using the same mechanical coefficients. Figure 3c,d compares the two approaches for a representative passive breath. Although the ventilator–lung model reproduced the inspiratory pressure rise and plateau, it did not capture the early expiratory pressure rebound, resulting in differences in the reconstructed expiratory flow.

**Figure 3:**
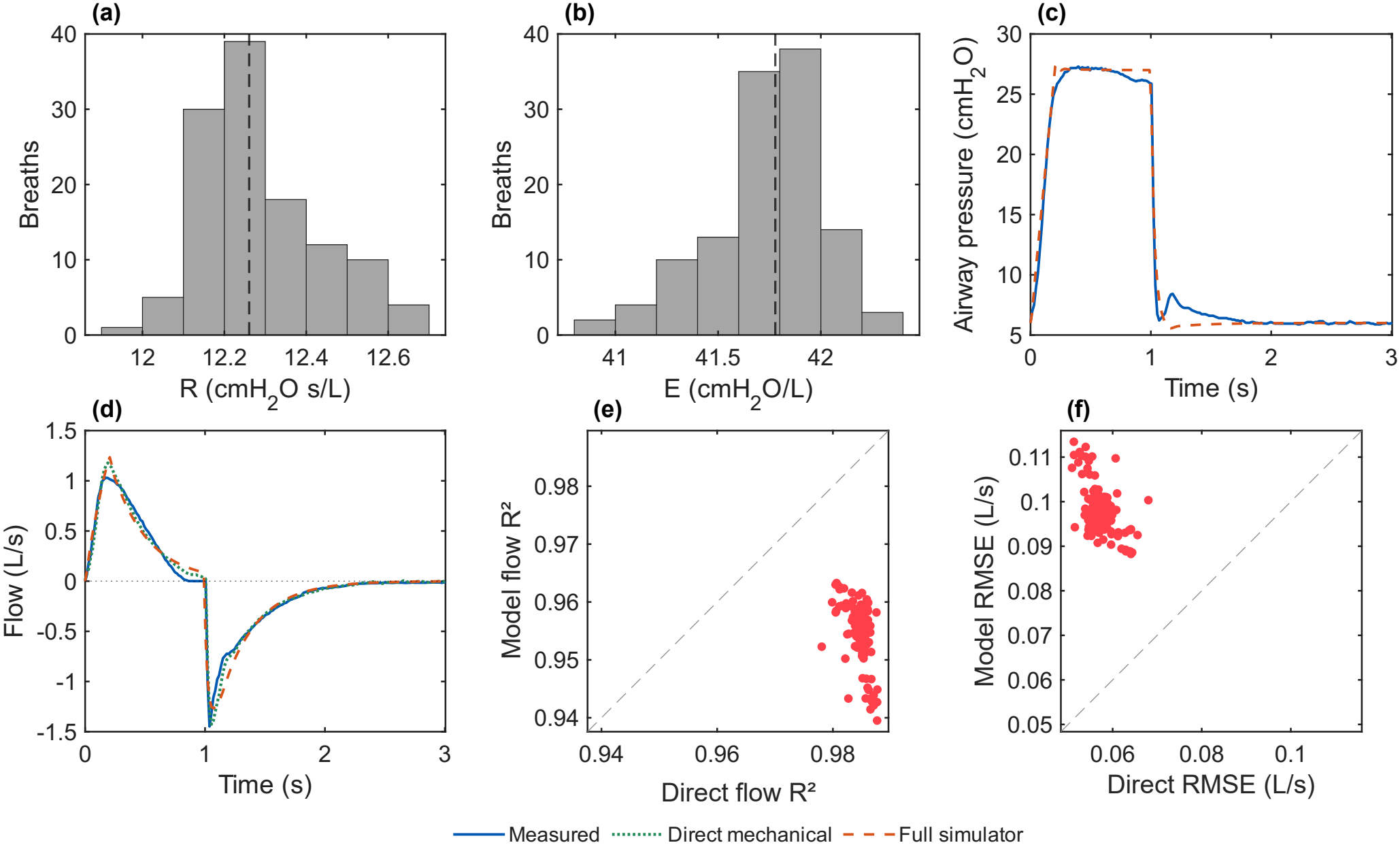
Passive respiratory mechanics and flow reconstruction. (a,b) Distributions of resistance and elastance estimated from individual passive breaths (dashed lines indicate median values). (c,d) Comparison of recorded and reconstructed pressure and flow for a representative passive breath (breath 24). (e,f) Comparison of flow *R*^2^ and RMSE between direct reconstruction and the ventilator–lung model for individual passive breaths (dashed lines indicate equality).

To examine whether these differences were consistent across the passive breaths, we compared the flow *R*^2^ and RMSE obtained using the two approaches for each breath (Fig. 3e,f). Direct reconstruction yielded higher *R*^2^ and lower RMSE for every breath, although both approaches showed good agreement with the recorded flow (Supplementary Table S2). This comparison provides a passive reference for the PSV simulations.

### 3.2 Residual pressure during PSV

Using the median resistance and elastance estimated from the passive breaths, we calculated residual pressure for each PSV waveform. Figure 4a–c shows the recorded pressure and flow and the corresponding residual pressure. The negative pressure excursions varied in both magnitude and duration across waveforms. Figure 4d compares the minimum residual pressure obtained for each PCV breath and PSV waveform. Although nonzero residuals were observed during PCV, the residuals during PSV were more negative and showed greater variation (Supplementary Table S2). These findings indicate that the passive mechanical model alone cannot fully account for the recorded pressure during PSV.

**Figure 4:**
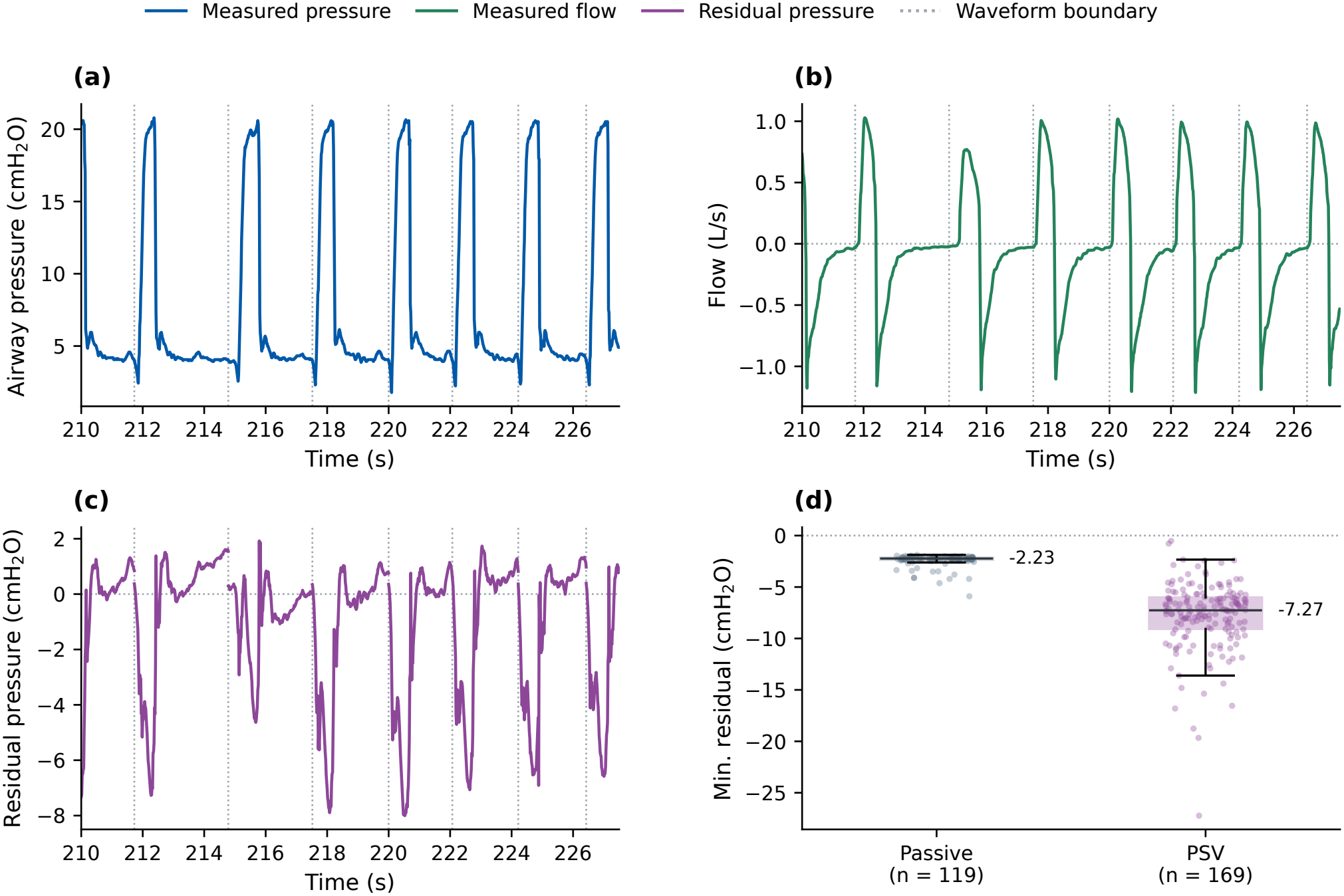
Residual pressure during PSV. (a,b) Recorded airway pressure and flow. (c) Corresponding residual pressure (dotted lines indicate waveform boundaries). (d) Distribution of minimum residual pressure during PCV and PSV. Each dot represents one PCV breath or PSV waveform.

### 3.3 Selection of inspiratory-trigger parameters

We next examined how the pressure-trigger threshold and persistence duration affected the simulated ventilator response. Of the 45 parameter combinations, 18 reproduced the assigned inspiration counts and yielded valid outputs for all 43 development waveforms. The remaining combinations either resulted in incomplete simulations or produced an incorrect number of inspirations in at least one waveform (Fig. 5a). Several ineligible combinations nevertheless yielded high waveform scores (Fig. 5b,c). Among the eligible combinations, the highest median joint waveform score was obtained with a pressure-trigger threshold of 3.0625 cmH_2_O and a persistence duration of 1 ms. However, the differences in scores among the leading eligible combinations were small (inset in Fig. 5c and Supplementary Table S6).

**Figure 5:**
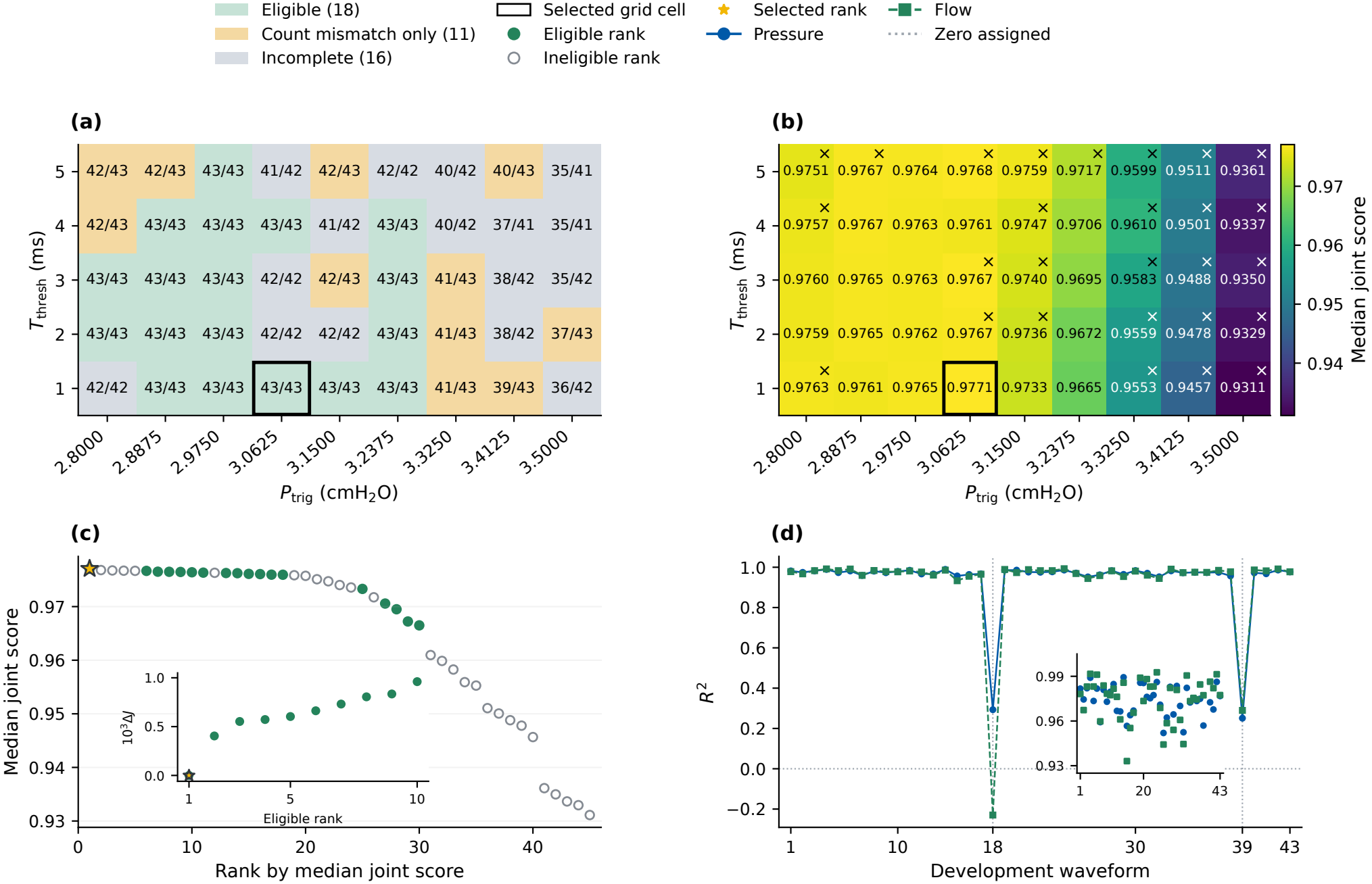
Selection of inspiratory-trigger parameters. (a) Completed simulations and correct inspiration counts across 43 development waveforms per parameter combination. (b) Median joint waveform scores. Crosses indicate ineligible combinations, and the outline marks the selected combination. (c) Ranking by median joint waveform score. The inset shows the score differences from the best combination, scaled by 10^3^, for the ten leading eligible combinations. (d) Pressure and flow *R*^2^ for the selected combination. Dotted lines indicate waveforms with no assisted inspirations, and the inset magnifies the high-score range.

Figure 5d shows the pressure and flow *R*^2^ values for individual development waveforms using the selected parameters. The two marked waveforms had no assigned or simulated inspirations. Since pressure and flow varied over a relatively small range in these waveforms, even small absolute reconstruction errors could result in low *R*^2^ values. Excluding these waveforms from scoring changed the ranking of some parameter combinations but did not change the selected combination (Supplementary Note S3). Measured and simulated pressure and flow, together with residual pressure, are shown for 12 randomly selected development waveforms (Supplementary Figs. S7–S9).

### 3.4 Reconstruction of the evaluation waveforms

We next examined whether the trigger parameters selected using the development waveforms could reproduce the ventilator response across the evaluation waveforms without further adjustment. Figure 6a,b compares the recorded and simulated pressure and flow for five consecutive PSV waveforms. The ventilator–lung model reproduced the main pressure rises and plateaux, as well as the inspiratory and expiratory flow excursions. Although shown consecutively, each waveform was simulated separately. Additional examples from 12 randomly selected evaluation waveforms, together with their corresponding residual pressure, are shown in Supplementary Figs. S10–S12. The model reproduced the assigned number of assisted inspirations for all 126 evaluation waveforms. Figure 6c,d shows the individual joint waveform scores and the distributions of pressure, flow and joint waveform scores. The waveform scores and inspiration onset differences were comparable between the development and evaluation groups (Table 1). Additional pressure and flow error measures are reported in Supplementary Table S7. Two waveforms, 132 and 146, are highlighted in Fig. 6c. Waveform 132 contained two assisted inspirations, whereas waveform 146 exhibited a substantial difference between the recorded pressure notch and simulated inspiration onset. These waveforms are examined in the following section to better understand the controller response.

**Figure 6:**
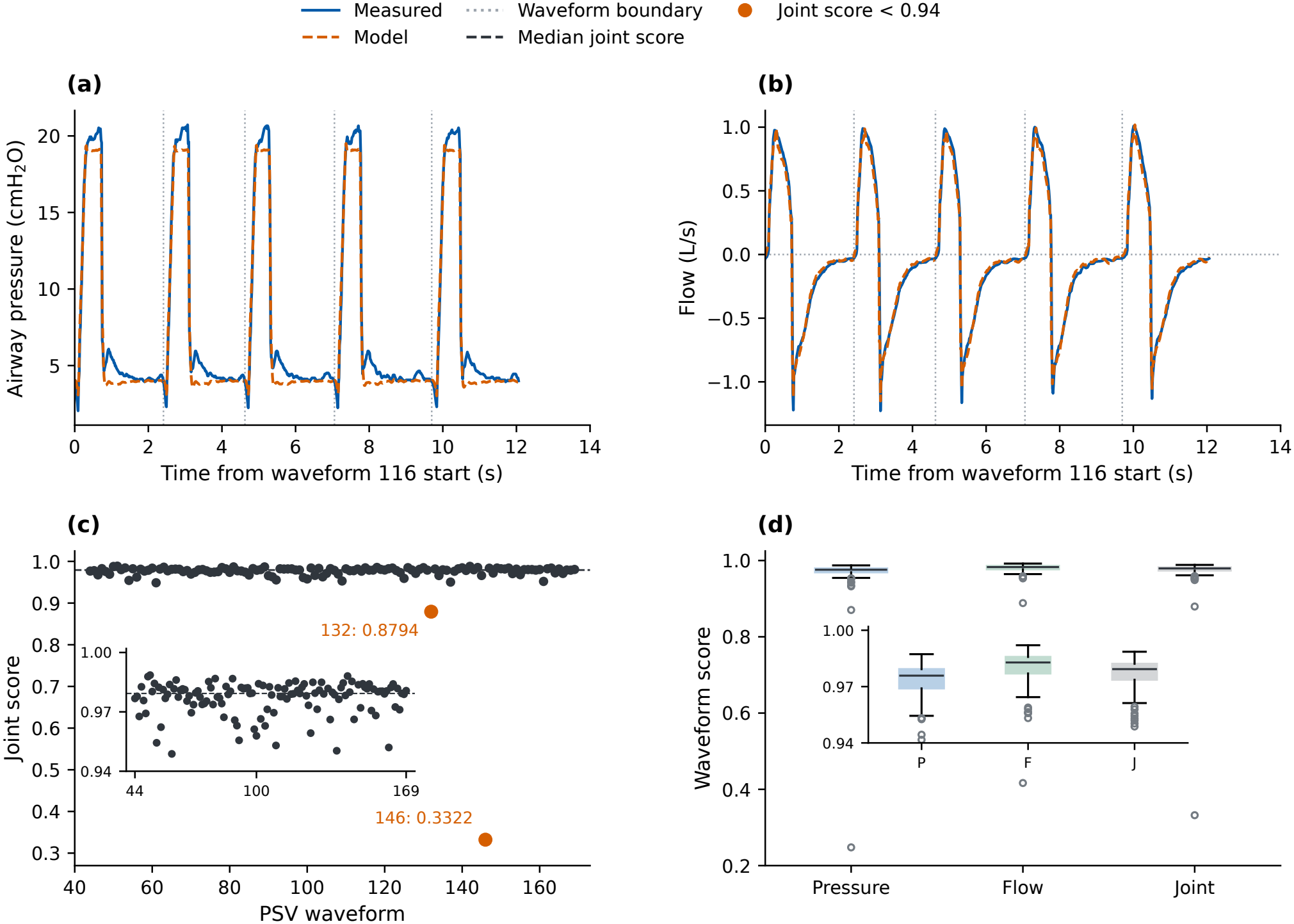
Reconstruction of the evaluation waveforms. (a,b) Recorded and simulated pressure and flow for five consecutive PSV waveforms numbered 116–120. (c) Joint waveform scores for individual evaluation waveforms. The dashed line indicates the median, and the orange markers highlight waveforms 132 and 146. (d) Distributions of pressure, flow and joint waveform scores. The insets magnify the high-score range.

**Table 1:**
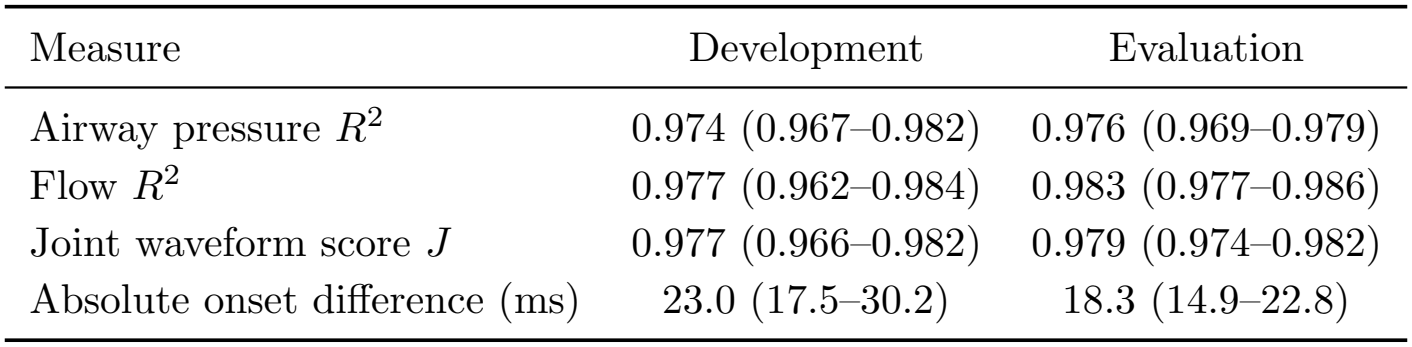
Comparison of waveform reconstruction and inspiration timing between the development and evaluation groups. Values are reported as median and interquartile range. Onset differences were calculated for 41 development and 125 evaluation waveforms with a single assisted inspiration and an accepted pressure notch.

| Measure | Development | Evaluation |
|---|---|---|
| Airway pressure *R*<sup>2</sup> | 0.974 (0.967–0.982) | 0.976 (0.969–0.979) |
| Flow *R*<sup>2</sup> | 0.977 (0.962–0.984) | 0.983 (0.977–0.986) |
| Joint waveform score *J* | 0.977 (0.966–0.982) | 0.979 (0.974–0.982) |
| Absolute onset difference (ms) | 23.0 (17.5–30.2) | 18.3 (14.9–22.8) |

### 3.5 Controller responses in atypical PSV waveforms

To understand how the controller responded to different residual-pressure waveforms, we examined waveform 132 with two assisted inspirations and waveform 18 with none. In waveform 132, the two pressure rises were separated by a flow reversal (Fig. 7a,b). The simulated controller also initiated inspiration twice, as indicated by the shaded intervals in Fig. 7a–c. Both inspirations were retained within a single waveform because the intervening negative-flow interval was shorter than the duration required for waveform segmentation. In contrast, the controller remained in expiration throughout waveform 18 despite the negative excursion in residual pressure (Fig. 7d–f). Thus, the initiation of inspiration depends on whether the resulting airway pressure satisfies the trigger threshold and persistence conditions, rather than on the magnitude of residual pressure alone.

**Figure 7:**
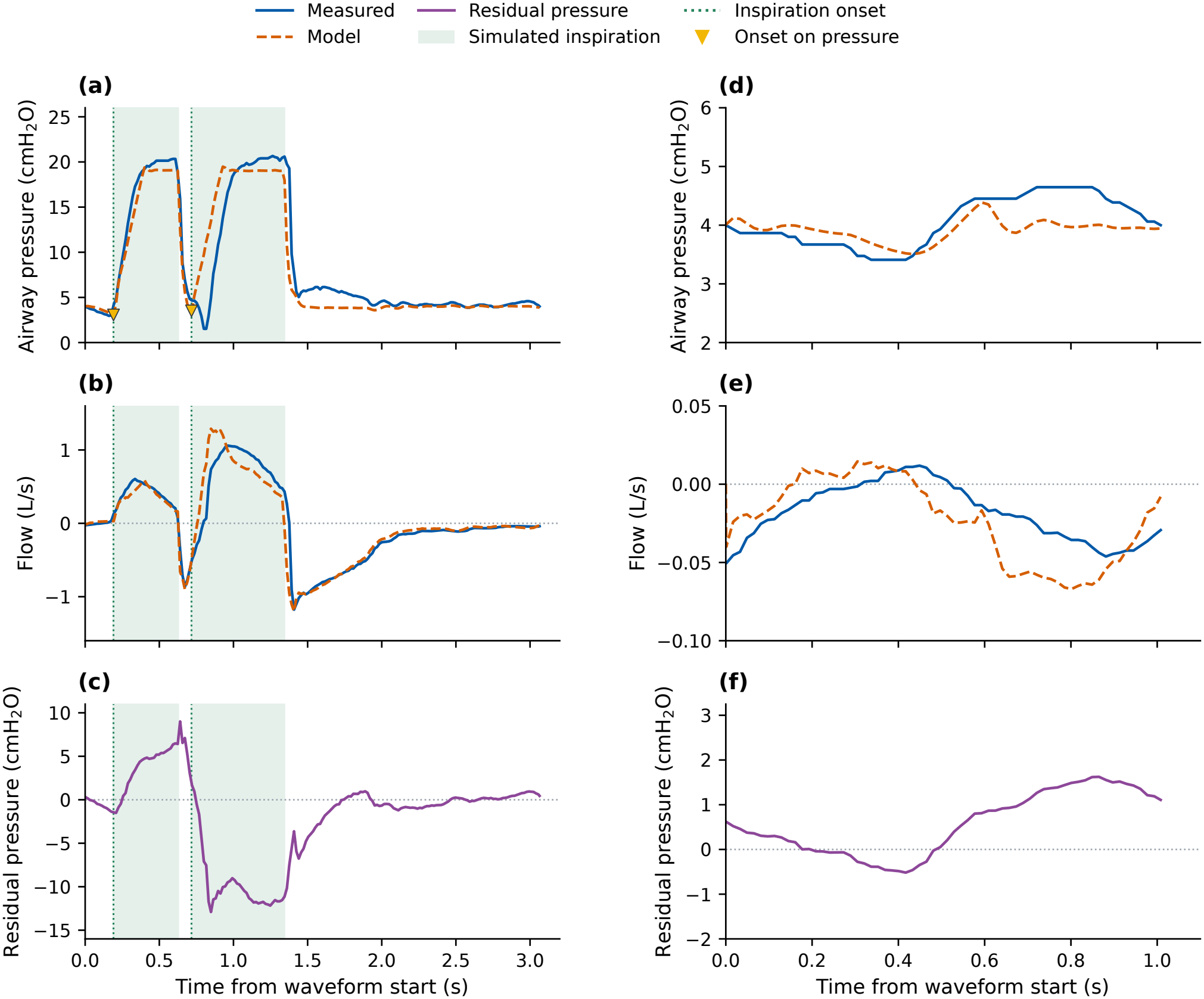
Controller responses to different residual-pressure waveforms. (a–c) Evaluation waveform 132 with two assisted inspirations. (d–f) Development waveform 18 with no assisted inspiration. Each panel group shows airway pressure, flow and residual pressure, respectively. Shaded intervals indicate simulated inspirations, and dotted lines mark their onsets.

Whereas these two examples illustrate differences in the number of assisted inspirations, waveform 146 illustrates a difference in their timing. Although the controller reproduced the assigned inspiration count, simulated inspiration began approximately 453 ms after the recorded pressure notch (Supplementary Fig. S13a). The initial decrease in simulated airway pressure did not reach the trigger threshold, and inspiration began only after a subsequent threshold crossing. Thus, most of the onset difference arose before the threshold was reached rather than during the persistence duration. Since the recorded and simulated pressures decreased at nearly the same time, the simulated inspiration was shorter than the recorded inspiration.

## 4 Discussion

Previous studies have described dyssynchronous waveform features [17, 18], reconstructed waveforms using nonlinear respiratory mechanics [21], generated PSV waveforms using prescribed patient effort [24, 25], and identified reduced-order models from clinical PSV recordings [29]. However, reproducing pressure and flow waveforms does not necessarily establish whether the ventilator responds to patient effort in the same manner as during the recorded interaction. We therefore adapted the controlled-ventilation model of Tamburrano et al. [22, 23] to incorporate waveform-derived residual pressure and explicit phase switching, and calibrated the trigger parameters to reproduce both the waveforms and the number of assisted inspirations. By keeping residual pressure unchanged while varying the controller parameters, the approach allows us to examine how different ventilator responses can arise under the same representation of patient effort. This is particularly relevant to the study of patient–ventilator dyssynchrony.

The count criterion excluded several parameter combinations with high waveform scores, while the leading eligible combinations had similar scores but different onset differences. Thus, inspiration-count agreement, waveform agreement and onset timing provide complementary information, consistent with clinical waveform studies that consider both the occurrence and timing of assistance [5, 6]. Moreover, the resampling analysis showed that the ranking depended on the composition of the development group (Supplementary Note S3). The selected parameter combination therefore does not establish a unique controller configuration. Incorporating timing information into future calibration procedures may help distinguish between combinations with comparable waveform agreement, particularly when investigating timing-related dyssynchrony.

Although the fixed mechanical baseline allowed us to examine the controller response without varying respiratory mechanics, the missed expiratory pressure rebound and nonzero residuals during PCV indicate limitations of the ventilator–lung model and the passive equation of motion, respectively. These observations are consistent with previous studies describing the limitations of simple mechanical representations of ventilator waveforms [16, 17, 19]. Moreover, factors such as gas compression and nonlinear respiratory mechanics can influence model-based estimates of patient effort [12, 14]. Residual pressure should therefore be interpreted as the pressure not accounted for by the passive mechanical model rather than a direct measurement of patient effort. More detailed respiratory mechanics may help distinguish patient effort from other contributions to residual pressure.

The differences in onset timing illustrate the usefulness of explicitly modeling pressure sensing and phase switching. In waveform 146, the model allowed us to attribute most of the simulated onset discrepancy to delayed threshold crossing rather than the persistence duration. However, this does not establish why the clinical ventilator responded differently. Moreover, the recorded pressure notch provides a waveform-based reference rather than a direct measurement of the onset of patient effort. Physiological studies have used oesophageal pressure to assess the timing of patient effort and the accuracy of its model-based estimates [6, 15]. Combining such measurements with synchronized ventilator event logs would help distinguish the timing of patient effort from the subsequent controller response. Since the selected persistence duration is shorter than the sampling interval of the clinical recording, it should not be interpreted as a measured device response time.

The PCV and PSV windows were obtained from the same recording nearly eleven hours apart and at different PEEP levels. Consequently, changes in respiratory mechanics or intrinsic PEEP, together with measurement errors, may have contributed to the residual pressure. Moreover, since residual pressure was calculated separately for each evaluation waveform, the waveform agreement demonstrates reconstruction within this recording rather than prospective prediction or generalization across patients. Simulating each waveform separately also neglects the mechanical and controller states carried over from one breath to the next. As discussed in previous work on the credibility of computational patient models [32], model evaluation should be considered in relation to its intended use. Continuous simulations, numerical convergence assessment, independent measurements of patient effort and recordings from additional patients and ventilators are therefore needed to assess the applicability of the approach under different ventilation conditions.

Beyond waveform reconstruction, systematically varying respiratory mechanics, patient effort and controller parameters may help identify conditions under which delayed triggering, ineffective efforts or repeated triggering arise. Extending the calibration procedure to expiratory cycling and pressure regulation would also allow other forms of patient–ventilator dyssynchrony to be investigated. With further physiological and numerical validation, such simulations could complement clinical waveform analysis and generate physiologically meaningful examples for evaluating automated dyssynchrony detection methods.

## 5 Conclusion

We combined waveform-derived residual pressure with a pneumatic ventilator–lung model to reconstruct recorded patient–ventilator interactions during PSV. The selected trigger parameters reproduced the assigned inspiration counts and most waveform characteristics in the evaluation group. However, differences in inspiration onset despite count agreement demonstrated the need to assess timing separately. By explicitly modeling the controller response, the approach allows the mechanisms contributing to differences in ventilator behavior to be investigated. With further physiological and numerical validation, the model could provide a basis for understanding how respiratory mechanics, patient effort and controller settings jointly contribute to patient–ventilator dyssynchrony.

## CRediT authorship contribution statement

Suvakash Dey: Methodology, Software, Formal analysis, Investigation, Validation, Visualization, Writing – original draft. Suvin Shetty: Investigation, Data curation. Arpita Dwivedy: Investigation, Data curation. Bradford J. Smith: Methodology, Writing – review & editing. Deepak K. Agrawal: Conceptualization, Methodology, Formal analysis, Validation, Writing – original draft, Writing – review & editing, Supervision, Project administration, Funding acquisition.

## Data availability

The clinical ventilator waveform data are not publicly available due to institutional and patient confidentiality requirements.

## Code availability

The computational model and analysis scripts used in this study are available from the corresponding author upon reasonable request.

## Declaration of generative AI and AI-assisted technologies in the manuscript preparation process

During the preparation of this manuscript, the authors used ChatGPT (OpenAI) to assist with manuscript organization and language refinement. The authors reviewed and edited the resulting content and take full responsibility for the published article.

## References

[1] B. Oto, J. Annesi, R.J. Foley, Patient–ventilator dyssynchrony in the intensive care unit: A practical approach to diagnosis and management, Anaesth. Intensive Care 49 (2021) 86–97. doi:10.1177/0310057X20978981.

[2] C.S.H. Sassoon, Triggering of the ventilator in patient–ventilator interactions, Respir. Care 56 (2011) 39–51. doi:10.4187/respcare.01006.

[3] P.D. Sottile, B. Smith, J.N. Stroh, D.J. Albers, M. Moss, Flow-limited and reverse-triggered ventilator dyssynchrony are associated with increased tidal and dynamic transpulmonary pressure, Crit. Care Med. 52 (2024) 743–751. doi:10.1097/CCM.0000000000006180.

[4] M.J. de Bie, P.J. Rietveld, F. van der Velde-Quist, N. van Geloven, J.W.M. Snoep, E. de Jonge, A. Schoe, The association between patient–ventilator asynchrony and clinical outcomes in mechanically ventilated patients: A systematic review, Crit. Care Med. 53 (2025) e2261–e2270. doi:10.1097/CCM.0000000000006816.

[5] E. Mireles-Cabodevila, M.T. Siuba, R.L. Chatburn, A taxonomy for patient–ventilator interactions and a method to read ventilator waveforms, Respir. Care 67 (2022) 129–148. doi:10.4187/respcare.09316.

[6] F. Mojoli, M. Pozzi, A. Orlando, I.M. Bianchi, E. Arisi, G.A. Iotti, A. Braschi, L. Brochard, Timing of inspiratory muscle activity detected from airway pressure and flow during pressure support ventilation: the waveform method, Crit. Care 26 (2022) 32. doi:10.1186/s13054-022-03895-4.

[7] J.H.T. Bates, Lung Mechanics: An Inverse Modeling Approach, Cambridge University Press, Cambridge, UK, 2009. doi:10.1017/CBO9780511627156.

[8] G.A. Iotti, A. Braschi, J.X. Brunner, A. Palo, M.C. Olivei, Noninvasive evaluation of instantaneous total mechanical activity of the respiratory muscles during pressure support ventilation, Chest 108 (1995) 208–215. doi:10.1378/chest.108.1.208.

[9] F. Vicario, A. Albanese, N. Karamolegkos, D. Wang, A. Seiver, N.W. Chbat, Noninvasive estimation of respiratory mechanics in spontaneously breathing ventilated patients: A constrained optimization approach, IEEE Trans. Biomed. Eng. 63 (2016) 775–787. doi:10.1109/TBME.2015.2470641.

[10] J. Reinders, B. Hunnekens, N. van de Wouw, T. Oomen, Noninvasive breathing effort estimation of mechanically ventilated patients using sparse optimization, IEEE Open J. Control Syst. 1 (2022) 57–68. doi:10.1109/OJCSYS.2022.3180002.

[11] A. van Diepen et al., Model-based approaches for breath-to-breath estimation of patient effort during mechanical ventilation, 2024 IEEE International Symposium on Medical Measurements and Applications (MeMeA), Eindhoven, The Netherlands, 2024, Article 10596923. doi:10.1109/MeMeA60663.2024.10596923.

[12] D.P. Redmond, Y.S. Chiew, V. Major, J.G. Chase, Evaluation of model-based methods in estimating respiratory mechanics in the presence of variable patient effort, Comput. Methods Programs Biomed. 171 (2019) 67–79. doi:10.1016/j.cmpb.2016.09.011.

[13] J. Graßhoff, R.S.P. Warnaar, D.W. Donker, P. Rostalski, E. Oppersma, Continuous and noninvasive respiratory effort monitoring: a narrative review of emerging techniques, J. Intensive Care 14 (2026) 9. doi:10.1186/s40560-026-00852-z.

[14] A. van Diepen et al., Evaluation of the accuracy of established patient inspiratory effort estimation methods during mechanical support ventilation, Heliyon 9 (2023) e13610. doi:10.1016/j.heliyon.2023.e13610.

[15] K. Lindup et al., The MIME framework for non-invasive longitudinal assessment of inspiratory effort during pressure support ventilation: A physiological validation study, Crit. Care 30 (2026) 612. doi:10.1186/s13054-026-06292-3.

[16] B.J. Smith, L.K.A. Lundblad, M. Kollisch-Singule, J. Satalin, G. Nieman, N. Habashi, J.H.T. Bates, Predicting the response of the injured lung to the mechanical breath profile, J. Appl. Physiol. 118 (2015) 932–940. doi:10.1152/japplphysiol.00902.2014.

[17] D.K. Agrawal, B.J. Smith, P.D. Sottile, D.J. Albers, A Damaged-Informed Lung Ventilator Model for Ventilator Waveforms, Front. Physiol. 12 (2021) 724046. doi:10.3389/fphys.2021.724046.

[18] D.K. Agrawal, B.J. Smith, P.D. Sottile, G. Hripcsak, D.J. Albers, Quantifiable identification of flow-limited ventilator dyssynchrony with the deformed lung ventilator model, Comput. Biol. Med. 173 (2024) 108349. doi:10.1016/j.compbiomed.2024.108349.

[19] J.N. Stroh, B.J. Smith, P.D. Sottile, G. Hripcsak, D.J. Albers, Hypothesis-driven modeling of the human lung–ventilator system: A characterization tool for Acute Respiratory Distress Syndrome research, J. Biomed. Inform. 137 (2023) 104275. doi:10.1016/j.jbi.2022.104275.

[20] C. Zhou, J.G. Chase, J. Knopp, et al., Virtual patients for mechanical ventilation in the intensive care unit, Comput. Methods Programs Biomed. 199 (2021) 105912. doi:10.1016/j.cmpb.2020.105912.

[21] C. Zhou, J.G. Chase, Q. Sun, J. Knopp, M.H. Tawhai, T. Desaive, K. Möller, G.M. Shaw, Y.S. Chiew, B. Benyo, Reconstructing asynchrony for mechanical ventilation using a hysteresis loop virtual patient model, Biomed. Eng. Online 21 (2022) 16. doi:10.1186/s12938-022-00986-9.

[22] P. Tamburrano, P. De Palma, A.R. Plummer, E. Distaso, R. Amirante, Simulink modelling for simulating intensive care mechanical ventilators, E3S Web Conf. 197 (2020) 07007. doi:10.1051/e3sconf/202019707007.

[23] P. Tamburrano, F. Sciatti, E. Distaso, L. Di Lorenzo, R. Amirante, Validation of a Simulink model for simulating the two typical controlled ventilation modes of intensive care units mechanical ventilators, Appl. Sci. 12 (2022) 2057. doi:10.3390/app12042057.

[24] L. Hao et al., A novel method to evaluate patient–ventilator synchrony during mechanical ventilation, Complexity 2020 (2020) 4828420. doi:10.1155/2020/4828420.

[25] A. van Diepen et al., A model-based approach to generating annotated pressure support waveforms, J. Clin. Monit. Comput. 36 (2022) 1739–1752. doi:10.1007/s10877-022-00822-4.

[26] T. Bakkes et al., Automated detection and classification of patient–ventilator asynchrony by means of machine learning and simulated data, Comput. Methods Programs Biomed. 230 (2023) 107333. doi:10.1016/j.cmpb.2022.107333.

[27] L. Hao et al., An adversarial learning approach to generate pressure support ventilation waveforms for asynchrony detection, Comput. Methods Programs Biomed. 250 (2024) 108175. doi:10.1016/j.cmpb.2024.108175.

[28] S.D. Deb, S. Dey, D.K. Agrawal, Synthesis of ventilator dyssynchrony waveforms using a hybrid generative model and a lung model, Biomed. Signal Process. Control 117 (2026) 109452. doi:10.1016/j.bspc.2026.109452.

[29] K. Lindup, M. Bertoni, F. Padula, A. Visioli, Reconstruction of pressure support ventilation signals: A virtual patient set, IFAC J. Syst. Control 35 (2026) 100379. doi:10.1016/j.ifacsc.2026.100379.

[30] S.D. Deb, S. Patra, S. Shetty, A. Dwivedy, D.K. Agrawal, Physiology-informed weak supervision for ventilator waveform segmentation and phase delineation, Biomed. Signal Process. Control 133 (2027) 112077. doi:10.1016/j.bspc.2026.112077.

[31] Maquet Critical Care AB, Servo-i 8.02 Pocket Guide: Modes of Ventilation, Invasive and Non-invasive, MX-8049 Rev. 01, 2020, pp. 19–20, 27–29. Manufacturer’s pocket guide.

[32] B. Parvinian, P. Pathmanathan, C. Daluwatte, F. Yaghouby, R.A. Gray, S. Weininger, T.M. Morrison, C.G. Scully, Credibility evidence for computational patient models used in the development of physiological closedloop controlled devices for critical care medicine, Front. Physiol. 10 (2019) 220. doi:10.3389/fphys.2019.00220.

