## Supplemental File for "Waveform-Based Calibration of Inspiratory Triggering in a Ventilator–Lung Model of Pressure-Support Ventilation"

[1]Koita Centre for Digital Health, Indian Institute of Technology Bombay, Mumbai, India
[2]Dr. L. H. Hiranandani Hospital, Mumbai, India
[3]Department of Bioengineering, University of Colorado Denver, Anschutz Medical Campus, Aurora, CO 80045, USA
[4]Section of Pulmonary and Sleep Medicine, Department of Pediatrics, University of Colorado Denver, Anschutz Medical Campus, Aurora, CO 80045, USA
[5]Department of Biosciences and Bioengineering, Indian Institute of Technology Bombay, Mumbai, India
*Corresponding author: dkagrawal@iitb.ac.in

### S1 Waveform preparation and passive settings

Pressure and flow were sampled at 62.5 Hz, and flow was converted to L/s. Breaths and PSV waveforms were identified using sustained positive and negative flow (Table S1). Since flow onset may not coincide with the beginning of the pressure excursion, the start of each PSV waveform was refined using the most recent PEEP crossing within 19 samples of flow onset. If no crossing was found, the sample within the search interval with pressure closest to PEEP was selected. Volume change was then calculated by trapezoidal integration of flow from the start of each waveform. The PSV waveforms were divided chronologically into development and evaluation groups based on their start times. Since waveform segmentation was based on flow, a waveform could contain zero, one, or multiple assisted inspirations, as illustrated in Fig. S1.

**Table S1:** Recording windows and waveform segmentation parameters.

| Quantity | PCV | PSV |
|---|---|---|
| Window start (min) | 125.02 | 778.27 |
| Window duration (s) | 360 | 440 |
| Number of breaths/waveforms | 119 | 169 |
| Positive-flow persistence (ms) | 208 | 96 |
| Negative-flow persistence (ms) | 208 | 208 |
| PEEP search window (samples) | – | 19 |
| Development cut-off (s) | – | 110 |
| Development/evaluation waveforms | – | 43/126 |

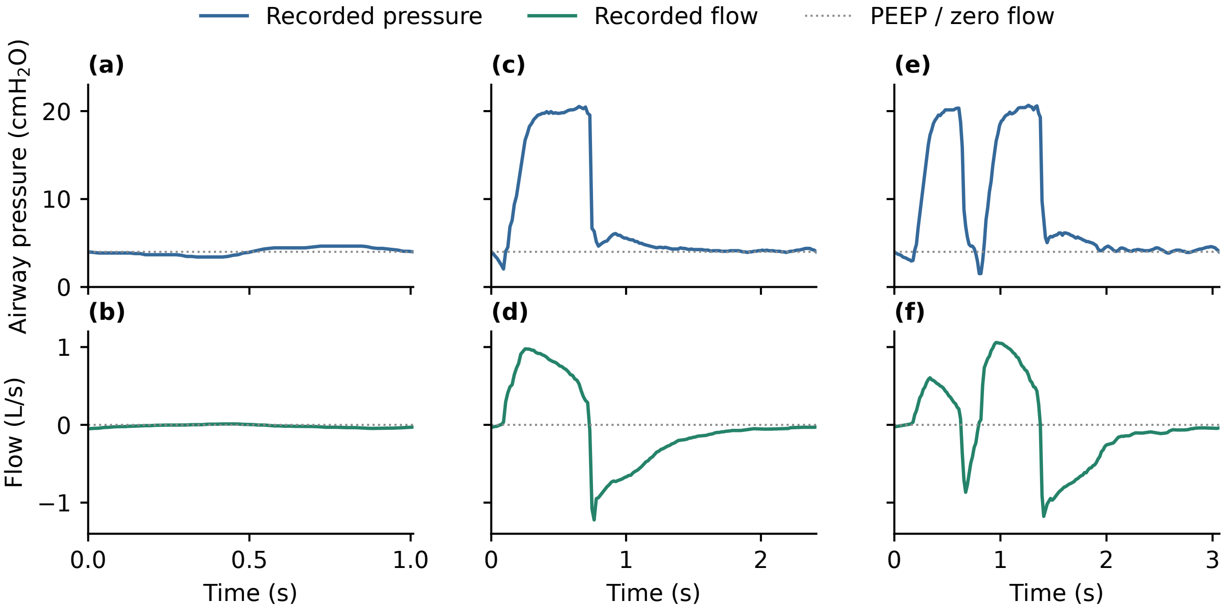


**Figure S1:** Recorded airway pressure and flow for PSV waveforms containing no assisted inspiration (a,b), one assisted inspiration (c,d) and two assisted inspirations (e,f). These examples illustrate the distinction between flow-based waveform segmentation and ventilator-assisted inspirations. Dotted lines indicate PEEP and zero flow.

Since the ventilator settings were not available directly, we estimated them from the passive PCV waveforms (Fig. S2). For each breath, PEEP and plateau pressure were taken as the median pressures during late expiration (0.20–0.03 s before the next breath) and the middle of inspiration (35–85%), respectively. The rise time was the interval between the first crossings of 5% and 95% of the pressure increment within the first 80% of inspiration. To exclude implausible setting estimates, we required inspiratory and expiratory durations of 0.20–3 s and 0.30–8 s, a pressure increment of 2–40 $cmH_2O$, and at least three samples in each pressure estimation window. The simulation settings were obtained from the median accepted estimates; expiratory time was calculated from the rounded respiratory rate and inspiratory time. Table S2 summarizes the fitted mechanics, residual pressure and reconstruction errors.

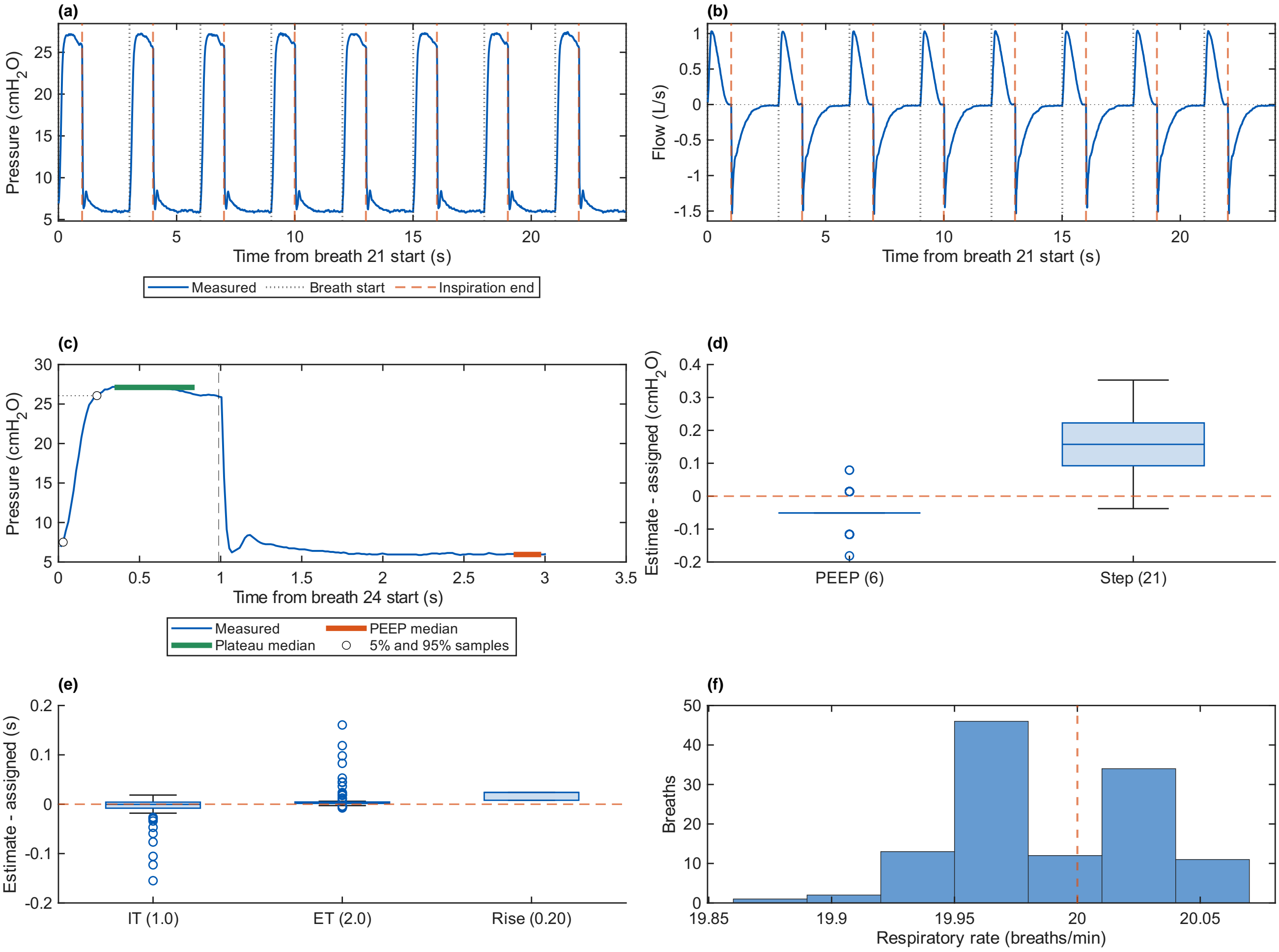


**Figure S2:** Estimation of ventilator settings from passive PCV breaths. (a,b) Recorded pressure and flow in breaths 21–28. (c) Pressure estimation windows and rise-time crossings for breath 24. (d–f) Distribution of breath-wise estimates relative to the assigned settings.

**Table S2:** Passive mechanics, residual pressure and reconstruction accuracy. Values are median (IQR); paired comparisons use common recorded sample times. MAE is mean absolute error. Bias is simulated minus recorded flow (median only). Inspired volume is the integral of positive flow over the common interval.

| Measure | Median (IQR) |
| --- | --- |
| Resistance ($cmH_2O\,s/L$) | 12.26 (12.18–12.38) |
| Elastance ($cmH_2O/L$) | 41.78 (41.62–41.91) |
| Minimum residual, PCV ($cmH_2O$) | −2.23 (−2.37 to −2.14) |
| Minimum residual, PSV ($cmH_2O$) | −7.27 (−9.08 to −6.01) |
| Direct flow $R^2$, breath-specific | 0.985 (0.984–0.986) |
| Direct flow $R^2$, median mechanics | 0.985 (0.984–0.986) |
| Model pressure $R^2$ | 0.991 (0.990–0.991) |
| Model pressure RMSE ($cmH_2O$) | 0.88 (0.84–0.93) |

| Paired flow comparison | Direct calculation | Ventilator–lung model |
| --- | --- | --- |
| Flow $R^2$ | 0.985 (0.984–0.986) | 0.955 (0.953–0.958) |
| RMSE (L/s) | 0.057 (0.056–0.059) | 0.098 (0.095–0.101) |
| MAE (L/s) | 0.034 (0.034–0.035) | 0.057 (0.055–0.058) |
| Bias (mL/s) | −0.4 | −4.5 |
| Peak expiratory flow error (L/s) | 0.132 (0.067–0.169) | 0.263 (0.213–0.282) |
| Inspired-volume error (mL) | 12.3 (11.4–13.7) | 20.8 (19.5–22.7) |

### S2 Ventilator–lung model and controller implementation

Figures S3 and S4 show how the controlled-ventilation model of Tamburrano et al. [1; 2] was adapted for this study. A damper replaced the directional lung restrictions so that the same fitted resistance could be used during inspiration and expiration. The damper and spring act on a piston of area $A = 0.01\ \mathrm{m}^2$. With $R$ in $\mathrm{cmH_2O\,s/L}$ and $E$ in $\mathrm{cmH_2O/L}$, the corresponding damping and spring coefficients in SI units are $b = 98.0665 \times 10^3 A^2 R$ and $k = 98.0665 \times 10^3 A^2 E$. During PSV, residual pressure produces a force $F = -98.0665 A P_{\mathrm{res}}$ on the piston, whereas during PCV the applied force is zero. Table S3 lists the common model parameters.

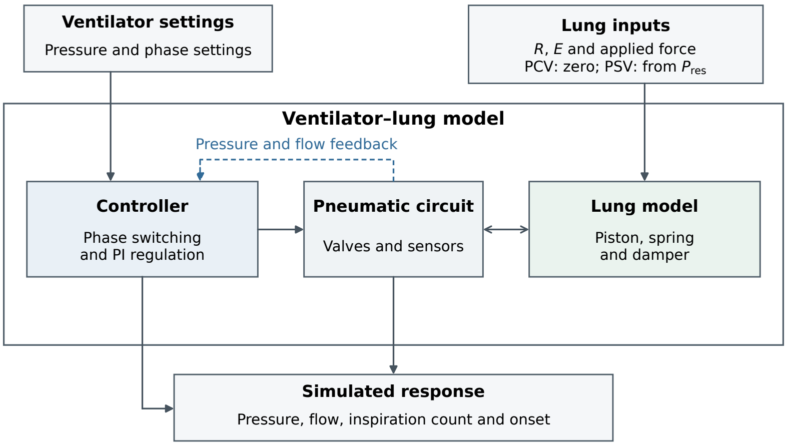


**Figure S3:** Overview of the ventilator–lung model, showing how ventilator settings, respiratory mechanics, and applied force determine simulated airway pressure and flow. Dashed arrows indicate feedback to the controller.

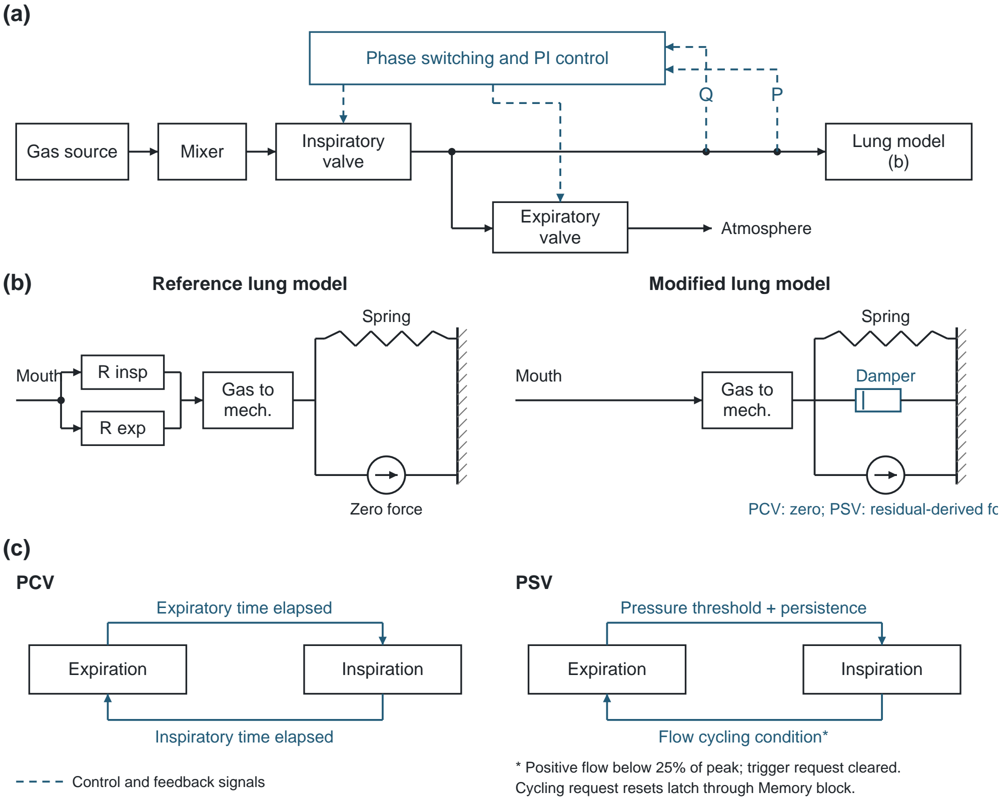


**Figure S4:** Adaptation of the controlled-ventilation model for PSV. (a) Pneumatic circuit. (b) Reference and modified lung subsystems, showing the mechanical representation of resistance, elastance, and applied force. (c) Time-based phase switching in PCV and pressure-triggered, flow-cycled phase switching in PSV.

**Table S3:** Common physical and numerical model parameters.

| Parameter | Value |
| --- | --- |
| Supply pressure differential; atmospheric reference (bar) | 2; 1 |
| Additional oxygen setting | 0 |
| Gas constant (J/(kg K)) | 287.1 |
| Pipe area ($m^2$); length parameter (m) | 0.001; 5 |
| Piston area ($m^2$) | 0.01 |
| Inspiratory PI gains $(K_p, K_i)$ | 22, 3500 |
| Expiratory PI gains $(K_p, K_i)$ | 25, 8000 |
| Solver; relative tolerance | ode15s; $10^{-3}$ |

Each simulation started from the same initial state within its ventilation mode, so the response did not depend on the preceding simulated waveform. The zero-force simulations used to prepare these states and the settings used for reconstruction are given in Tables S4 and S5, respectively.

**Table S4:** Initial-state preparation.

| Quantity | PCV | PSV |
| --- | --- | --- |
| Duration (s) | 6 | 4 |
| $R$ ($\mathrm{cmH_2O\,s/L}$) | 12.25 | 12.336 |
| $E$ ($\mathrm{cmH_2O/L}$) | 42 | 42.436 |
| PEEP / pressure increment ($\mathrm{cmH_2O}$) | 6 / 21 | 4 / 15 |
| Rise time (s) | 0.20 | 0.20 |
| Trigger threshold ($\mathrm{cmH_2O}$) | – | 3.325 |
| Persistence (ms) | – | 40 |

**Table S5:** Mode-specific simulation settings.

| Quantity | PCV | PSV |
| --- | --- | --- |
| Resistance ($\mathrm{cmH_2O\,s/L}$) | $R_i$ | 12.26 |
| Elastance ($\mathrm{cmH_2O/L}$) | $E_i$ | 41.78 |
| PEEP / pressure increment ($\mathrm{cmH_2O}$) | 6 / 21 | 4 / 15 |
| Rise time (s) | 0.20 | 0.20 |
| Inspiratory / expiratory time (s) | 1 / 2 | Event-determined |
| Respiratory rate (breaths/min) | 20 | – |
| Cycling fraction of peak flow | – | 0.25 |
| Selected trigger threshold ($\mathrm{cmH_2O}$) | – | 3.0625 |
| Selected persistence (ms) | – | 1 |
| Applied force | Zero | From residual pressure |

The pressure reference rises linearly from PEEP to $\mathrm{PEEP} + \Delta P$ during the prescribed rise time and returns to PEEP at expiration. In PSV, the timer accumulates while the pressure sensed downstream of the pipe is at or below the trigger threshold and resets otherwise. Inspiration begins once the accumulated time exceeds the persistence duration. Expiration is requested when positive flow falls below 25% of peak inspiratory flow, and the trigger request has cleared. The cycling request resets the inspiration latch through a Memory block. Inspiration counts and onset times were obtained from rising transitions of the simulated inspiration state.

#### S3 Controller calibration and sensitivity

Inspiration counts were assigned from the recorded pressure and flow. Waveforms 18 and 39 contained no assisted inspiration, whereas waveform 132 contained two because the intervening flow reversal was shorter than the segmentation criterion (Fig. S5). The remaining waveforms contained one assisted inspiration. No independent measurement of ventilator phase or patient effort was available.

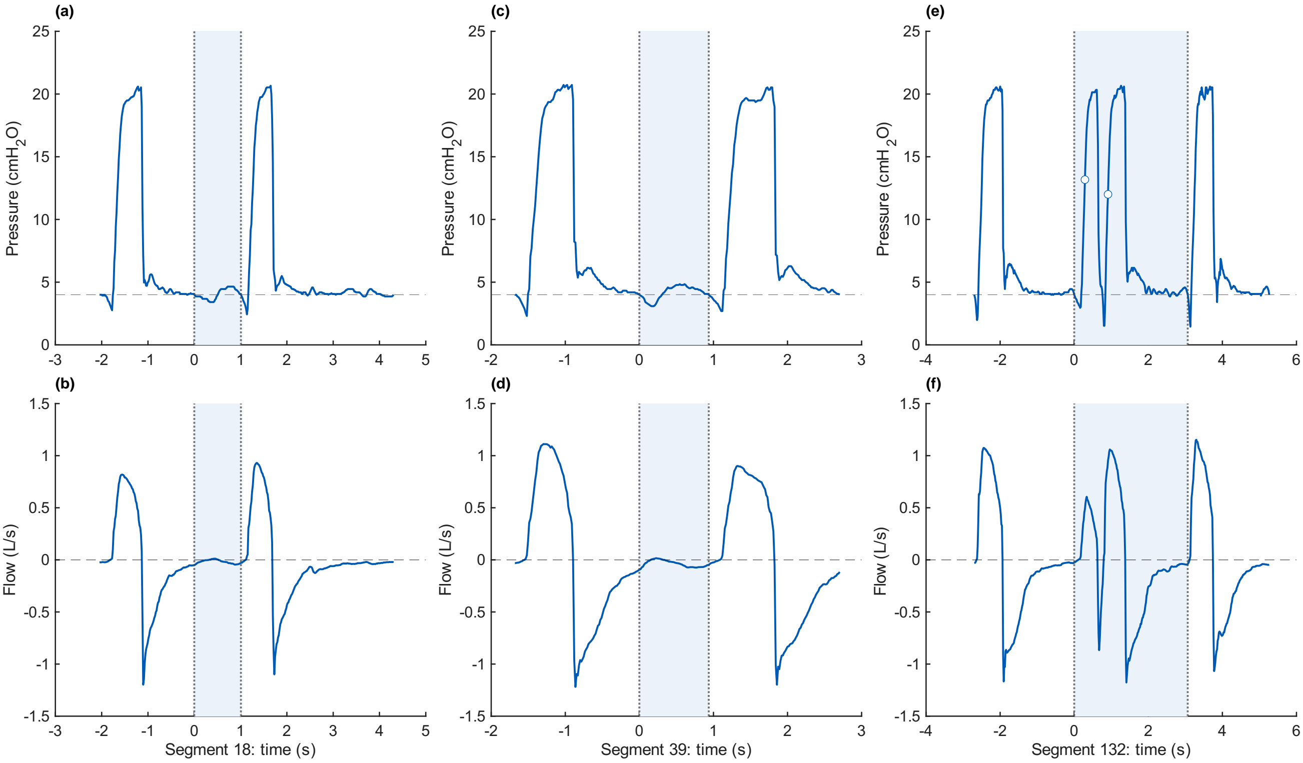


**Figure S5:** Assignment of inspiration counts from recorded pressure and flow. Waveforms 18 (a,b) and 39 (c,d) contain no assisted inspiration, whereas waveform 132 (e,f) contains two. Shading marks the waveform interval.

The calibration grid comprised nine pressure thresholds (2.80–3.50 cm$H_2O$, step 0.0875) and five persistence durations (1–5 ms, step 1 ms). A simulation was considered incomplete if it ended more than two median recorded sample intervals before the target duration; each run had a 90-s timeout. Only combinations with completed simulations, finite waveform scores, and matching inspiration counts for all development waveforms were ranked.

The ten leading combinations are listed in Table S6. To examine the effect of development waveform selection, we repeated the ranking after excluding the two zero-inspiration waveforms, after bootstrap resampling (20,000 samples), and after omitting contiguous blocks of 1, 5, 8 or 10 waveforms. Eligibility remained unchanged. Excluding the zero-inspiration waveforms did not change the selected combination; however, it ranked first in only 27.5% of bootstrap samples, and the ranking also varied with the omitted blocks.

**Table S6:** Ten leading eligible parameter combinations. Onset difference is the median absolute difference from the recorded notch in the 41 single-inspiration waveforms.

| Rank | Threshold (cm$H_2O$) | Persistence (ms) | Median $J \times 10^3$ | Onset (ms) |
| ---: | ---: | ---: | ---: | ---: |
| 1 | 3.0625 | 1 | 977.067 | 23.0 |
| 2 | 2.8875 | 4 | 976.663 | 41.5 |
| 3 | 2.8875 | 3 | 976.515 | 41.0 |
| 4 | 2.9750 | 1 | 976.495 | 33.4 |
| 5 | 2.8875 | 2 | 976.464 | 40.0 |
| 6 | 2.9750 | 5 | 976.405 | 37.5 |
| 7 | 2.9750 | 4 | 976.336 | 36.5 |
| 8 | 2.9750 | 3 | 976.262 | 35.5 |
| 9 | 2.9750 | 2 | 976.233 | 34.3 |
| 10 | 2.8875 | 1 | 976.107 | 38.8 |

### S4 Waveform reconstruction and timing evaluation

To complement the dimensionless waveform scores, we calculated errors in pressure, flow, and inspired volume on the recorded sample times (Table S7). Inspired volume was obtained by integrating positive flow over the entire waveform, such that it includes both inspirations when two are present. Pressure bias was negative in both groups, whereas inspired-volume errors were similar.

To identify a timing reference, we smoothed the recorded pressure using a three-sample moving average and located the steepest rise within the first 0.80 s. The preceding pressure minimum within 0.25 s was accepted as the notch if the pressure had risen by at least 0.20 $cmH_2O$ from that minimum to the point of steepest rise. The difference between simulated onset and this notch is shown in Fig. S6 for waveforms with one assigned and one simulated inspiration and a detected notch.

**Table S7:** Additional pressure and flow errors for the development and evaluation waveforms. Values are median (IQR), except for signed bias, which is reported as median. Peak and inspired-volume errors are absolute differences between recorded and simulated values.

| Measure | Development | Evaluation |
| --- | --- | --- |
| Pressure RMSE ($cmH_2O$) | 0.93 (0.78–1.11) | 0.93 (0.86–1.08) |
| Pressure MAE ($cmH_2O$) | 0.58 (0.54–0.62) | 0.63 (0.57–0.68) |
| Pressure bias ($cmH_2O$) | −0.48 | −0.49 |
| Flow RMSE (L/s) | 0.065 (0.050–0.081) | 0.064 (0.058–0.078) |
| Flow MAE (L/s) | 0.035 (0.029–0.039) | 0.037 (0.034–0.041) |
| Flow bias (mL/s) | −3.4 | −3.6 |
| Peak pressure error ($cmH_2O$) | 1.12 (1.07–1.21) | 1.20 (1.13–1.29) |
| Peak inspiratory flow error (L/s) | 0.048 (0.035–0.063) | 0.023 (0.011–0.036) |
| Inspired-volume error (mL) | 23.7 (21.6–26.5) | 23.1 (21.6–25.3) |

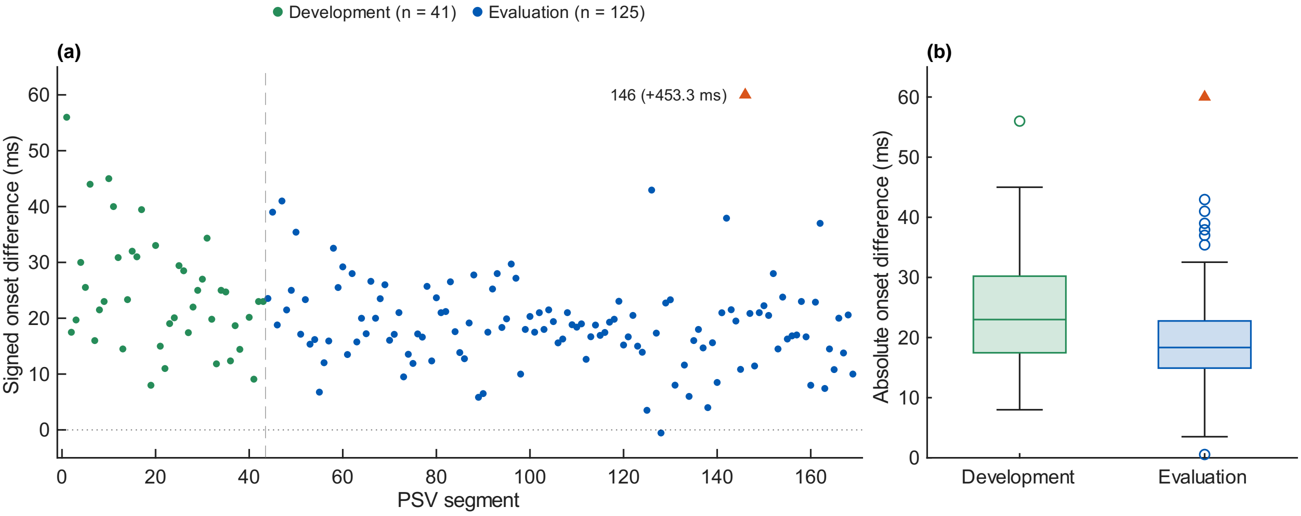


**Figure S6:** Comparison of inspiration timing in the development and evaluation groups. (a) Signed and (b) absolute differences between simulated onset and the recorded pressure notch. Triangles at 60 ms mark waveform 146 (453.3 ms); its actual value was retained in calculations.

To illustrate the range of reconstructed responses without selecting waveforms based on agreement, we randomly sampled twelve waveforms without replacement from each group (Figs. S7–S12). Pressure and flow scales are consistent across figures, whereas the residual-pressure scale is consistent within each figure.

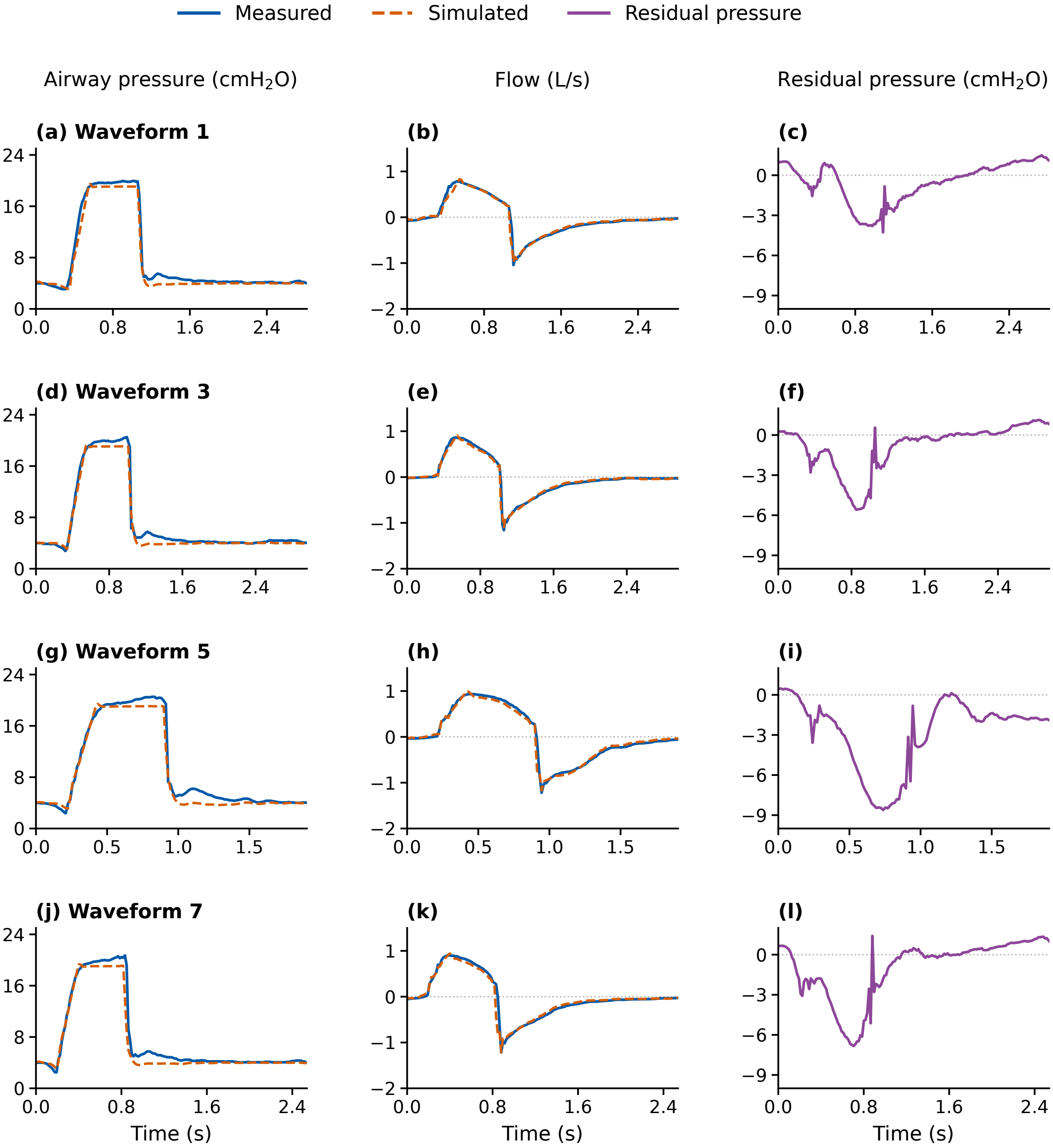


**Figure S7:** Randomly selected development waveforms 1 (a–c), 3 (d–f), 5 (g–i), 7 (j–l). Each row represents one waveform; the columns show recorded and simulated pressure, recorded and simulated flow, and residual pressure, respectively. Time is relative to waveform start.

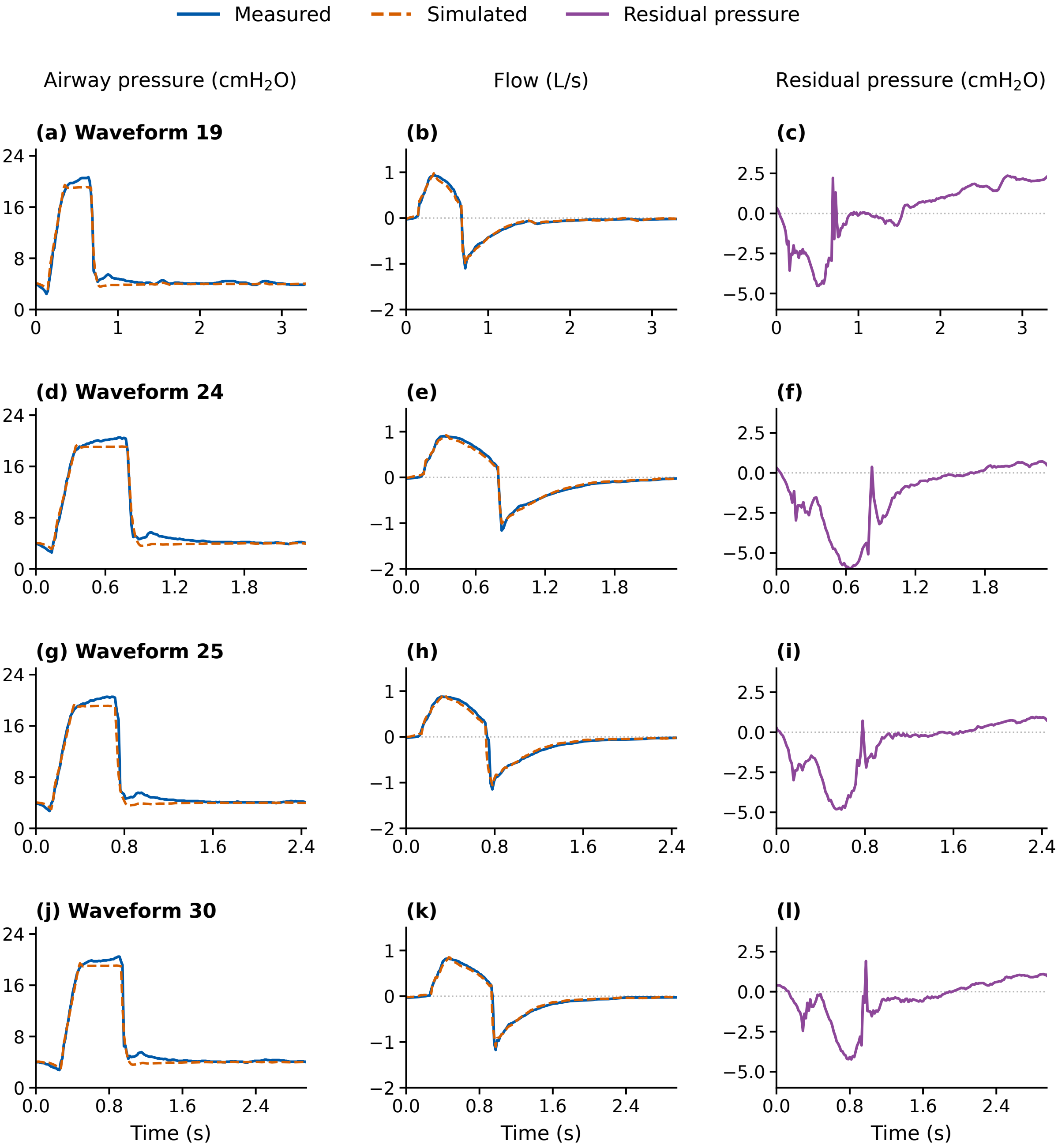


**Figure S8:** Randomly selected development waveforms 19 (a–c), 24 (d–f), 25 (g–i), 30 (j–l). Each row represents one waveform; the columns show recorded and simulated pressure, recorded and simulated flow, and residual pressure, respectively. Time is relative to waveform start.

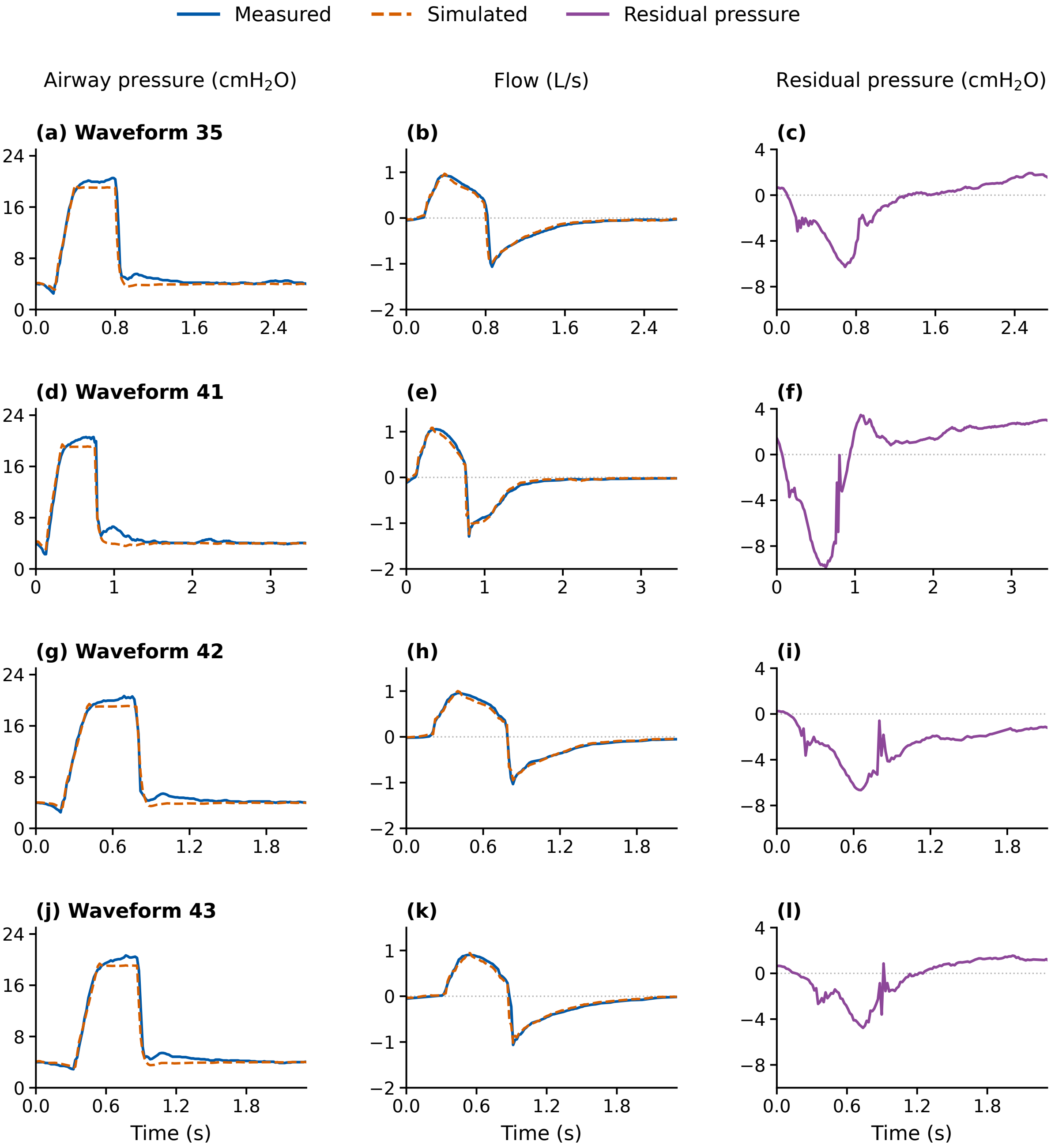


**Figure S9:** Randomly selected development waveforms 35 (a–c), 41 (d–f), 42 (g–i), 43 (j–l). Each row represents one waveform; the columns show recorded and simulated pressure, recorded and simulated flow, and residual pressure, respectively. Time is relative to waveform start.

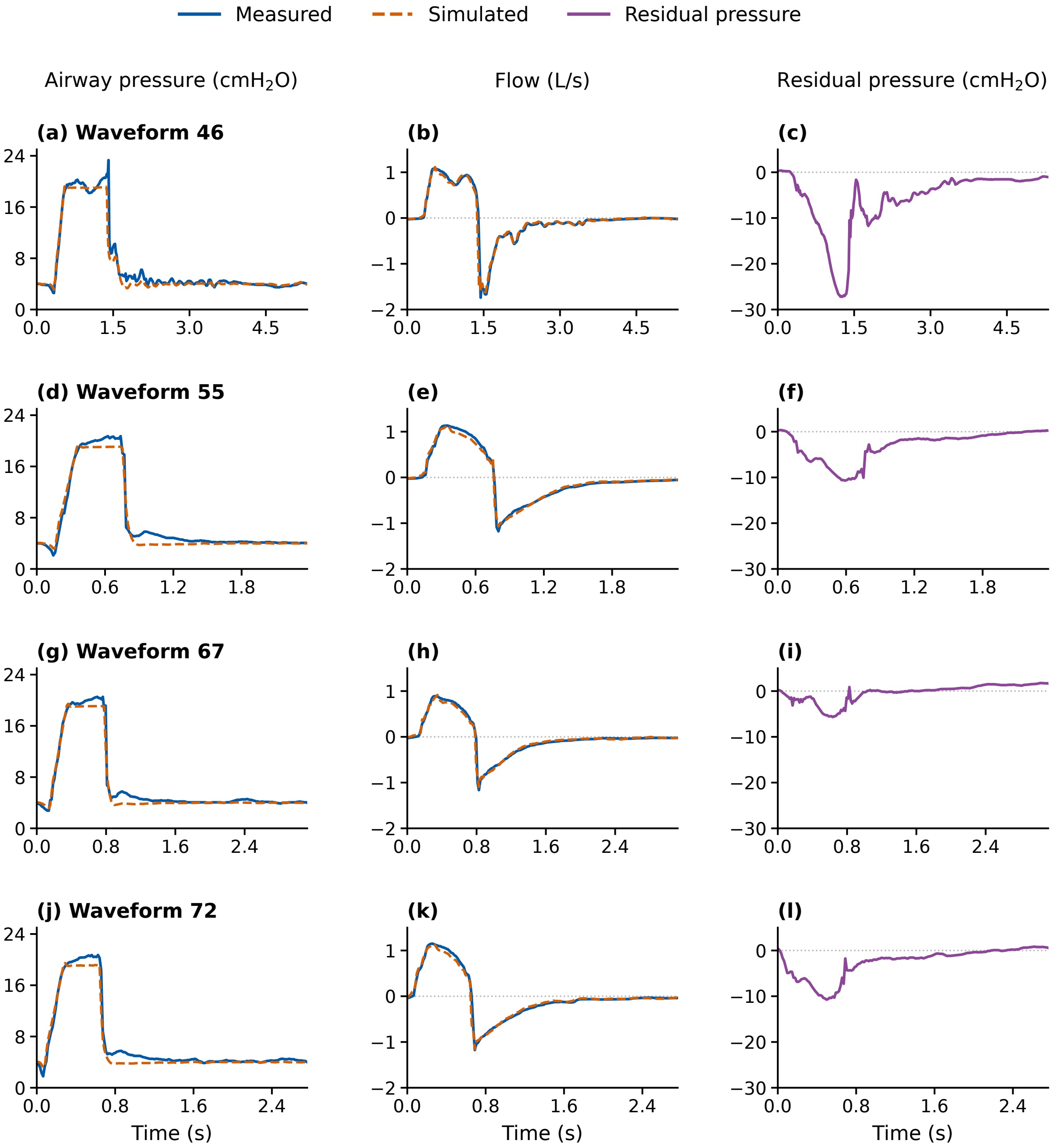


**Figure S10:** Randomly selected evaluation waveforms 46 (a–c), 55 (d–f), 67 (g–i), 72 (j–l). Each row represents one waveform; the columns show recorded and simulated pressure, recorded and simulated flow, and residual pressure, respectively. Time is relative to waveform start.

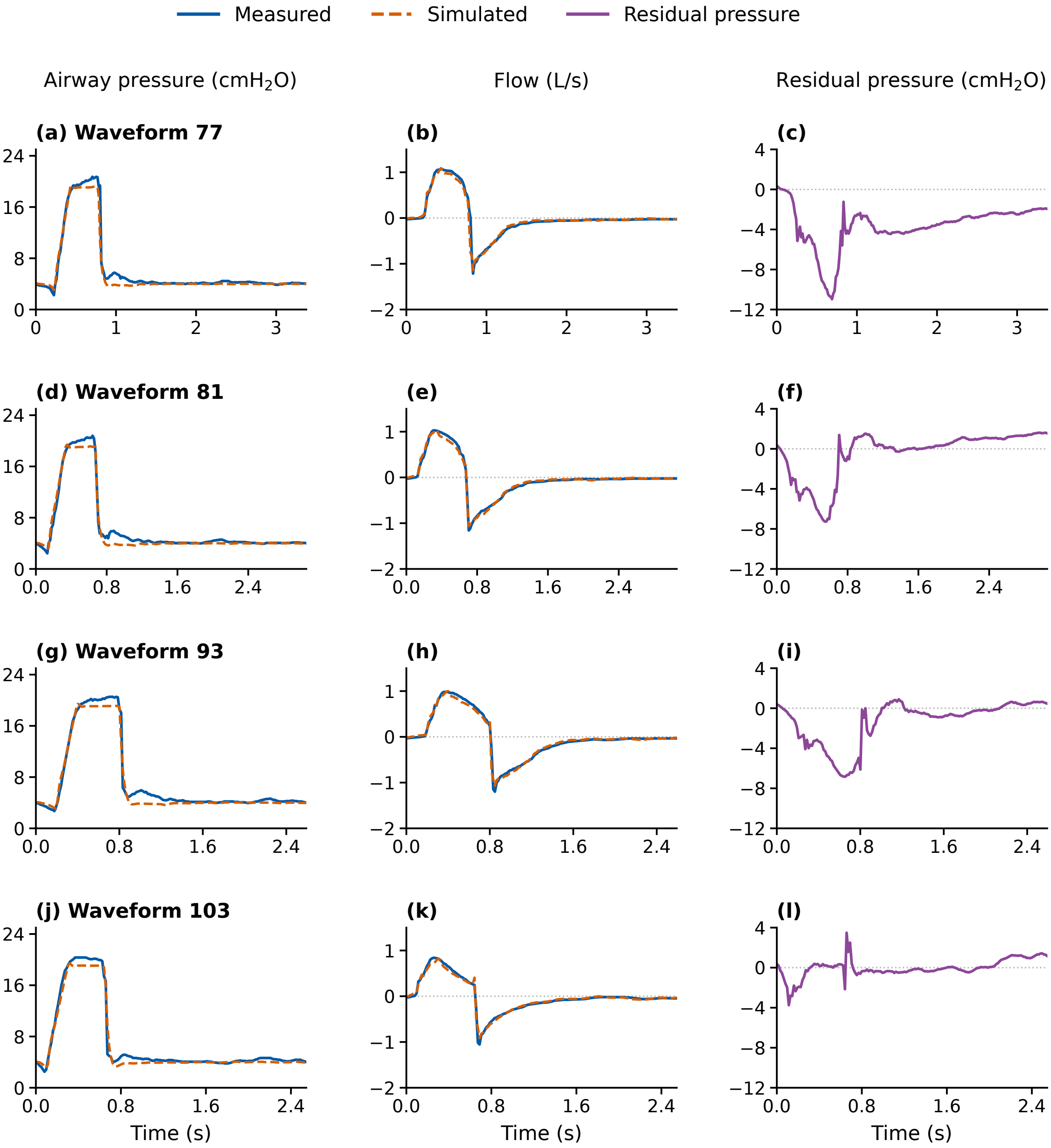


**Figure S11:** Randomly selected evaluation waveforms 77 (a–c), 81 (d–f), 93 (g–i), 103 (j–l). Each row represents one waveform; the columns show recorded and simulated pressure, recorded and simulated flow, and residual pressure, respectively. Time is relative to waveform start.

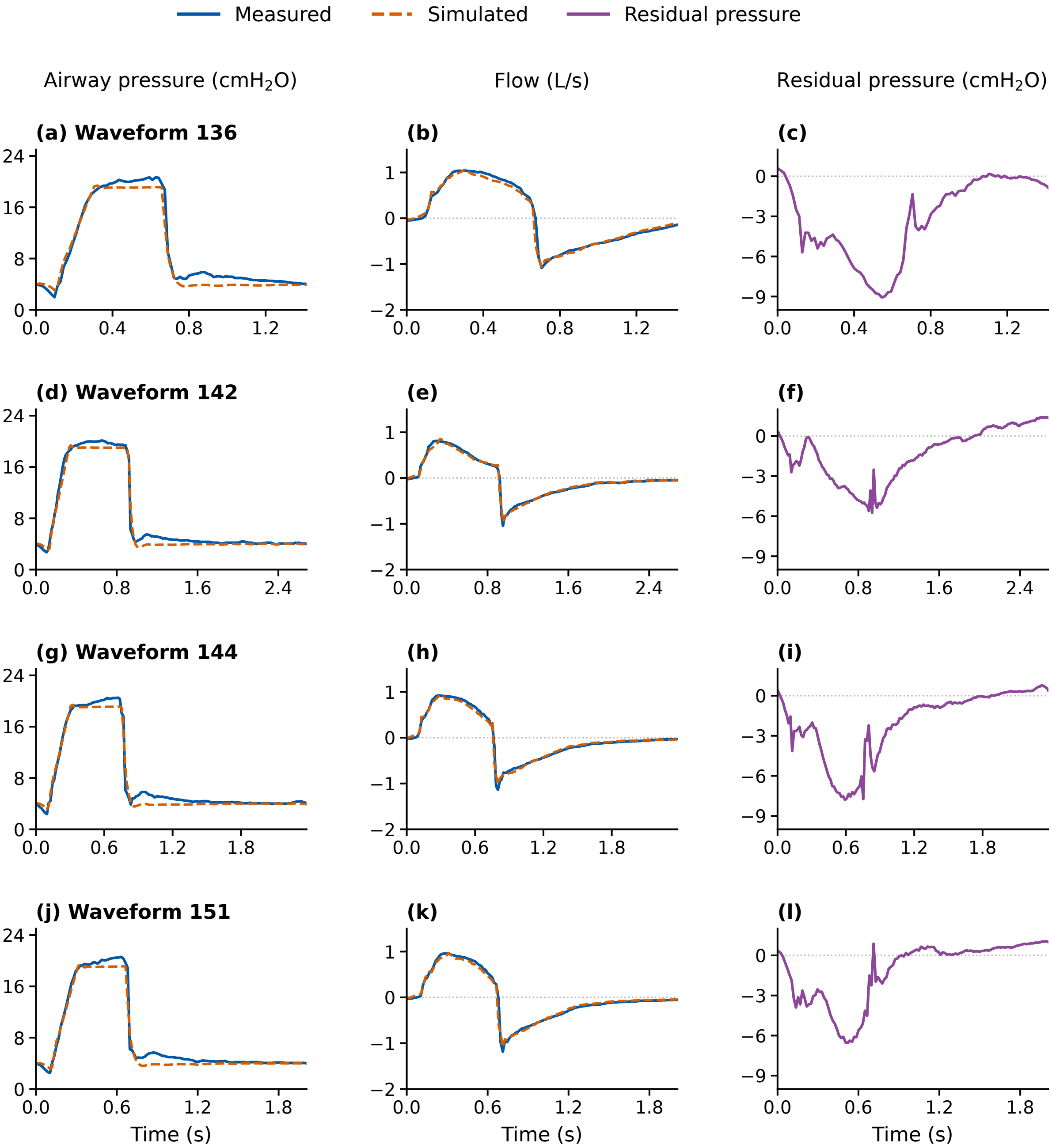


**Figure S12:** Randomly selected evaluation waveforms 136 (a–c), 142 (d–f), 144 (g–i), 151 (j–l). Each row represents one waveform; the columns show recorded and simulated pressure, recorded and simulated flow, and residual pressure, respectively. Time is relative to waveform start.

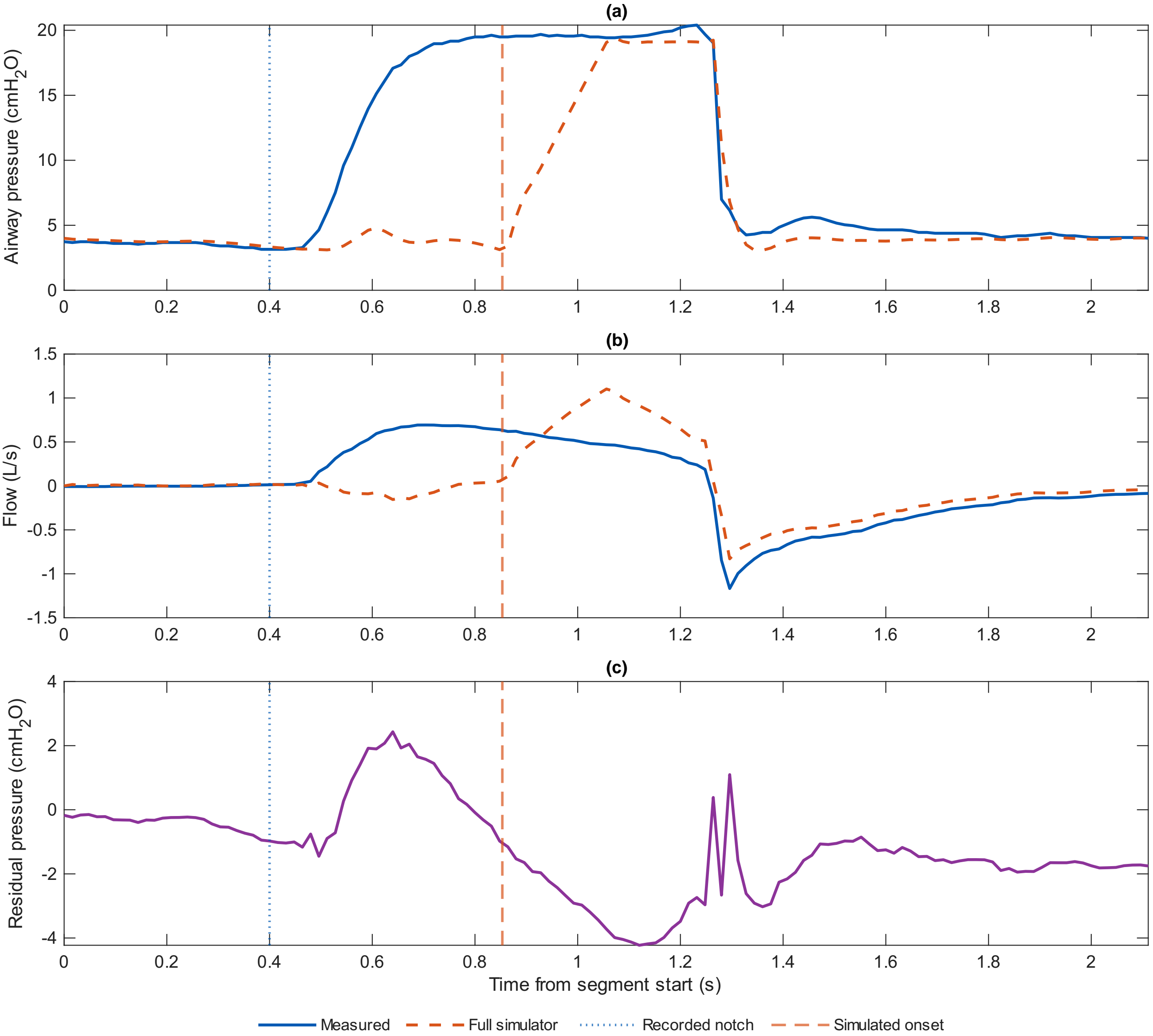


**Figure S13: Delayed simulated inspiration in waveform 146.** (a) Recorded and simulated airway pressure. (b) Recorded and simulated flow. (c) Residual pressure applied to the model. Dotted and dashed vertical lines indicate the recorded pressure notch at 0.400 s and the simulated inspiration onset at 0.853 s, respectively. The initial simulated pressure dip did not reach the trigger threshold, which was crossed only 1.1 ms before inspiration began. Thus, most of the 453 ms onset difference arose before the threshold was reached rather than during the persistence duration.

### References


[1] P. Tamburrano, P. De Palma, A.R. Plummer, E. Distaso, R. Amirante, Simulink modeling for simulating intensive care mechanical ventilators, E3S Web Conf. 197 (2020) 07007. doi:10.1051/e3sconf/202019707007.

[2] P. Tamburrano, F. Sciatti, E. Distaso, L. Di Lorenzo, R. Amirante, Validation of a Simulink model for simulating the two typical controlled ventilation modes of intensive care units mechanical ventilators, Appl. Sci. 12 (2022) 2057. doi:10.3390/app12042057.
